# Effects of a step-based physical activity program compared with usual care on functional capacity and heart-brain outcomes in individuals with heart failure with reduced ejection fraction: protocol for the STEP-IN multicenter randomized controlled trial

**DOI:** 10.64898/2026.12.06.26369762

**Authors:** Sol Vidal-Almela, Ana I. Manzano-Salcedo, Emilio J. Barranco-Moreno, Jesús G. Sánchez-Ramos, Silvia López-Fernández, Francisco M. Rodríguez-Santiago, Jairo H. Migueles, Javier Sanchez-Martinez, Lucía Sánchez-Aranda, Lucía Torres-Quintero, Javier Fernández-Ortega, Beatriz Fernandez-Gamez, Andrea Coca-Pulido, María Teresa Rodríguez-Palacios, Marcos Olvera-Rojas, Angel Toval, Isabel Martín-Fuentes, José P. Martínez-Barbero, Sara Moreno-Galiano, Patricio Solis-Urra, Thijs M. H. Eijsvogels, Esmée A. Bakker, Sophie H. Kroesen, Inge P. Salzmann, Anna Carlén, Irene Esteban-Cornejo, Rocío García-Orta, Eduardo Moreno-Escobar, Francisco B. Ortega

## Abstract

**Background:** People with heart failure with reduced ejection fraction (HFrEF) experience disabling symptoms of fatigue, dyspnea, low exercise tolerance and frequent hospitalizations, creating a significant burden for patients and healthcare systems. Physical activity (PA) represents a promising adjuvant to pharmacological treatments to improve patients’ functional capacity, reduce their symptoms, manage comorbidities related to cardiovascular- and brain-health (e.g., hypertension, dyslipidemia, cognitive impairment), and facilitate long-term PA maintenance. However, many patients with HFrEF have low PA levels, even after traditional structured exercise programs such as cardiac rehabilitation. In response, the STEP-IN trial aims to evaluate an individualized, digitally supported, remotely monitored step-based PA intervention adapted to the needs of people with HFrEF. The primary aim is to examine changes in functional capacity -a prognostic indicator of morbidity and mortality- after a 9-month step-based PA program compared to usual care in people with HFrEF.

**Methods:** This two-arm parallel, single-blind multicenter randomized controlled trial will enroll 200 adults with HFrEF (i.e., left ventricular ejection fraction <50%) and a NYHA functional class II-III from three hospitals in Andalucia, Spain. Participants are randomized 1:1 to a 9-month step-based PA intervention plus usual care, or usual care alone (i.e., guideline-directed medical therapy). The PA program uses behavior change techniques through Fitbit wearables, an online platform with real-time feedback, three face-to-face coaching sessions and WhatsApp messaging to progressively increase participants’ daily step count and cadence, with increments individually planned every 2 weeks. The primary outcome is the change in six-minute walk test distance from baseline to 9 months. Secondary clinical, mechanistic and behavioral outcomes include heart failure symptoms and limitations (Kansas City Cardiomyopathy Questionnaire), systemic inflammation (blood-based biomarkers), step metrics and 24h movement behaviors (StepWatch and Matrix accelerometers). The primary and most secondary outcomes are also assessed at months 3 and 12. Changes in additional heart- and brain-health outcomes are explored using echocardiography, neuroimaging and cognitive testing at baseline and 9 months.

**Discussion:** Positive findings will demonstrate improvements in functional capacity and 24h movement behaviors, and reductions in symptomatology and inflammation. If proven effective, the scalable nature of STEP-IN may facilitate its integration into routine clinical care.

**Trial registration:** ClinicalTrials.gov: <u>NCT07204834</u> (first posted October 2^nd^, 2025).

## Background

Cardiovascular disease is a leading cause of morbidity, mortality and economic burden globally [1]. Among the different cardiovascular diseases, heart failure (HF) has one of the highest hospitalization rates, with at least one admission per year, and a 5-year overall survival rate below 60% [2]. HF is a multifactorial syndrome caused by structural and/or functional abnormalities in the heart, often leading to disabling symptoms of fatigue, dyspnea, low exercise tolerance and fluid retention. There are two major phenotypes based on the left ventricular ejection fraction (LVEF): HF with reduced ejection fraction (HFrEF, with a LVEF <50%) and HF with preserved ejection fraction (HFpEF, with a LVEF ≥50%) [2]. Mortality may be higher in HFrEF than HFpEF, but overall differences are small [2]. Further, HF coexists with multiple comorbidities, including hypertension, coronary artery disease, diabetes and cognitive decline [3, 4]. Age is a major risk factor for developing HF; its prevalence rises from 1% in adults under 55 to over 10% in those 70 and older [2]. Given the global trend of population aging and increasing prevalence of modifiable cardiovascular disease risk factors, HF prevalence and HF-related hospital admissions are projected to rise significantly [3, 5]. In response, HF management requires ongoing treatment advancements and more tailored, integrated care strategies.

The clinical management of individuals with HF aims to: (i) lower their mortality risk, (ii) prevent hospitalizations, and (iii) improve patients’ functional capacity, clinical status and quality of life (QoL) [2]. To achieve these targets, a multidisciplinary approach is used, with polypharmacotherapy as cornerstone, followed by device therapy for cardiac rhythm control to reduce the risk of sudden death, and education related to self-care and healthy lifestyles. Despite advancements in HF care, patients’ symptoms, QoL and prognosis remain poor [6]. There is an urgent need to develop novel, feasible and effective lifestyle-based strategies that complement current pharmacological and surgical treatments.

Exercise training is recommended for patients with stable HF [2, 7]. Exercise programs have been shown to improve functional capacity (+20 to 50 meters in the six-minute walk test [6MWT] [8–11]), HF-related QoL (+2 to 10 points in Kansas City Cardiomyopathy Questionnaire [KCCQ] scores [12, 13]) and physical activity (PA) levels (+8 minutes/day in moderate- to vigorous-intensity PA [14]) when compared to usual care in patients with HF. Exercise-related improvements in 6MWT distance may be critical, as they have been linked to lower N-terminal pro-B-type natriuretic peptide (NT-proBNP – a marker of cardiac stress [15]), better QoL [16] and lower mortality (e.g., 17% risk reduction with 50-meter increase in 6MWT [17, 18]). Despite the exercise-derived health benefits, most patients with HF are insufficiently active [19], even after attending exercise-based cardiac rehabilitation programs [20, 21]. Exercise programs for individuals with HF have traditionally been center-based, supervised and over short timeframes (12-24 weeks), resulting in limited reach and maintenance of PA once the program ends [8, 22, 23]. Alternative accessible and scalable programs that meet the needs of patients with HF may help extend access and, importantly, support longer-term behavior change [24, 25].

Steps have gained popularity as a simple and robust metric of ambulatory PA [26, 27]. Step-based PA interventions offer several advantages: (i) steps are easily understood by patients and clinicians; (ii) steps can be measured with reasonable accuracy using widely available consumer-grade wearables (e.g., smart bands) [28, 29]; (iii) behavior-change techniques (e.g., self-monitoring, goal setting, feedback) can be easily implemented using step-based wearables to help people be active in the long term [24]; and, (iv) step goals can be achieved in any setting, at self-selected times and accumulated in shorter or longer bouts based on individual preference, which may address key barriers to engaging in PA (e.g., transportation and time constraints, variability in symptom severity [25]), while facilitating remote delivery and scalability in routine HF care. Nevertheless, increasing the step count alone may be insufficient to generate significant health benefits. In the WATCHFUL randomized controlled trial (RCT) (n=202 adults with HFrEF, 23% female), a 6-month pedometer-based PA program led to an increase in daily steps (+1,420, 95% CI: 749 to 2,091 steps/day in intervention vs. control group), yet, there was no between-group difference in 6MWT distance (mean difference 7.4 m; 95% CI -8.0 to 22.7) and most secondary outcomes [14]. Future step-based interventions may need to increase both the volume and intensity of PA to drive greater changes in 6MWT distance and additional health outcomes [30].

Addressing key knowledge gaps, STEP-IN has been designed to evaluate an individualized, digitally supported, remotely monitored, goal-oriented, step-based PA intervention adapted to the needs of individuals with HFrEF. This population was chosen because people with HFrEF frequently experience impaired exercise capacity and substantial functional limitations, reinforcing the rationale for interventions aimed at improving physical functioning [7]. By integrating evidence-based behavior change strategies, including wearable-based step monitoring and goal setting, a personalized online platform for real-time feedback, face-to-face coaching and biweekly messaging, the STEP-IN PA intervention aims to progressively increase participants’ daily step count and cadence. The overall objective of the STEP-IN trial is to evaluate the efficacy of this intervention in improving functional capacity, HF symptoms and limitations, systemic inflammation, PA levels, and associated heart-brain outcomes in patients with HFrEF.

### Study objectives

The primary objective is to examine the effects of a 9-month step-based PA intervention on functional capacity as measured by a 6MWT in adults with HFrEF, when compared to usual care (i.e., multidisciplinary guideline-directed medical therapy).

Secondary objectives are to examine the effects of a 9-month step-based PA intervention on: (i) patient-reported symptoms and limitations related to HF, (ii) blood-based biomarkers of systemic inflammation, (iii) steps metrics (e.g., number of daily steps, minutes at different cadence thresholds), and, (iv) 24-hour movement behaviors including PA, and sedentary and sleep behaviors, when compared to usual care.

Tertiary objectives are to determine the effects of the 9-month step-based PA intervention compared to usual care on a range of cardiovascular, brain and patient-reported outcomes, encompassing blood biomarkers, echocardiography, hemodynamic and anthropometric measures, brain imaging measures, physical function, psychosocial and lifestyle measures, cognition and clinical adverse events. We also aim to test the feasibility of the STEP-IN PA intervention.

Follow-up objectives are to evaluate the extent to which the effects on 6MWT, symptomatology, step metrics and 24-hour movement behaviors are maintained 3 months after the PA program ends in the intervention group when compared to usual care.

The primary hypothesis is that a 9-month step-based PA intervention will lead to greater increases in functional capacity as measured by a 6MWT when compared to usual care in patients with HFrEF. We also hypothesize that a 9-month step-based PA intervention will lead to greater improvements compared to usual care in: (i) patient-reported symptoms and limitations related to HF (i.e., higher points in the KCCQ Clinical Summary Score); (ii) blood-based biomarkers of systemic inflammation (e.g., reductions in hs-CRP and other pro-inflammatory markers, and increases in anti-inflammatory markers); (iii) the number of daily steps and minutes spent at different cadence thresholds; and, (iv) 24-hour movement behaviors, including higher levels of PA, less sedentary time and improved sleep quality.

## Methods

### Design and ethics

STEP-IN is a 2-arm parallel, single-blind multi-center RCT. The control group receives usual care, while the intervention group receives usual care plus a step-based PA program using a Google Fitbit wearable device, an online platform and interactions with the research team, including three in-person behavioral coaching sessions and regular messages via WhatsApp (Meta Platforms, Inc.) (**see Figure 1**). A hypothesis of superiority is tested (i.e., a step-based PA program produces better results than usual care).

**Figure 1.**
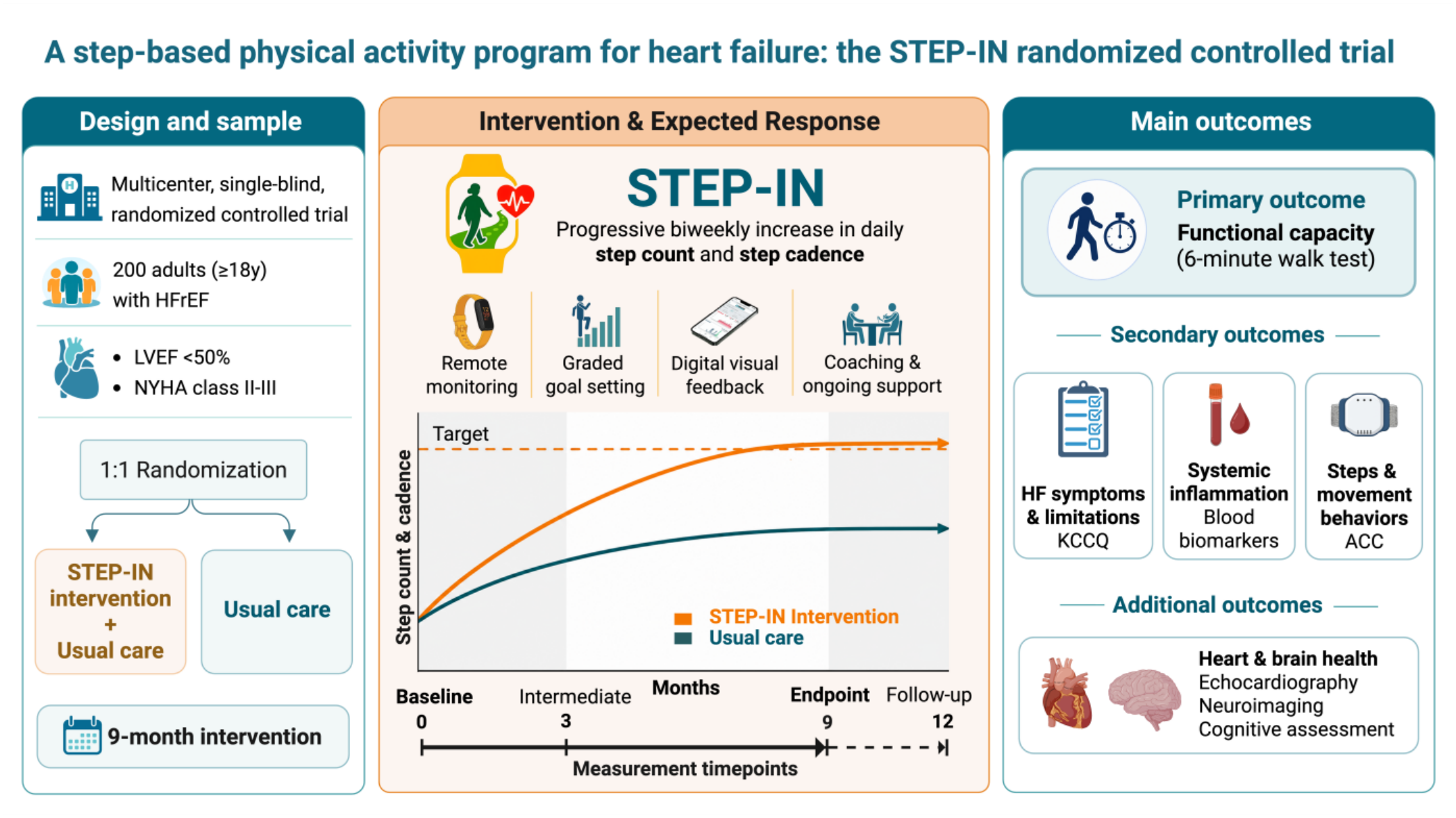
Graphical abstract summarizing the design, intervention, and outcomes of the STEP-IN trial. ACC: Accelerometers; HFrEF: Heart failure with reduced ejection fraction; KCCQ: Kansas City Cardiomyopathy Questionnaire; LVEF: Left ventricular ejection fraction; NYHA: New York Heart Association; y: years.

The trial aligns with the principles of the Declaration of Helsinki and has been approved by the Provincial Ethics Committee of Granada, Spain, (#SICEIA-2025-001172, approval date: 4^th^ July 2025). The trial was registered on Clinicaltrials.gov (NCT07204834) before enrolling the first participant (first posted October 2^nd^, 2025). The study protocol and statistical analysis plan will be made available in Clinicaltrials.gov. Eligible participants receive information about the study from their cardiologist; those who are interested in participating provide written informed consent before enrollment. Since participants’ blood samples are stored at the Andalusian Public Health System Biobank (Reference: B.0001601) during the study period, participants have the option to sign an additional informed consent so that any remaining blood samples upon completion of the STEP-IN project analyses can be donated free of charge to the Biobank and stored until requested by authorized researchers.

The study protocol has been designed considering the Standard Protocol Items: Recommendations for Interventional Trials (SPIRIT) 2025 guidelines [31, 32] and the WHO Trial Registration Data Set (**see suppl. 1**), with the intervention description further informed by the Template for Intervention Description and Replication (TIDieR) checklist [33] (**see suppl. 2**). Any significant changes to the protocol will be reported in the trial registry and to the Research Ethics Board as needed. Moreover, participants are insured under a social responsibility policy from the University of Granada. There are no financial rewards provided to participants for their involvement in the study. However, following recommendations to improve representativeness and retention in cardiovascular clinical trials [35, 36], we cover parking costs at our facility on evaluation days.

### Study co-creation: patient and public involvement (PPI)

We co-created the study procedures, outcomes and intervention components through an iterative stakeholder-engagement process with clinicians involved in HF care, international researchers and people with HF. Clinicians (i.e., cardiologists, nurses) provided input mostly on clinically relevant outcomes, clinical feasibility and safety considerations through several in-person round tables. Researchers with expertise in exercise physiology, PA behavioral interventions and cardiovascular diseases based in the Radboud university medical center (Nijmegen, the Netherlands) and the University of Granada provided input mostly on the intervention design, outcomes and the interface of the STEP-IN online platform through several online and in-person meetings. For instance, the interface was adapted to ensure that step count and cadence metrics were presented in a clear and understandable format for participants. The intervention coaching manual was adapted from a previous behavioral intervention in patients with coronary artery disease [37] and refined through feedback from clinicians and researchers. Upon receiving ethics approval, three patients reviewed materials for clarity and underwent the evaluation procedures, and two patients completed 4 to 8 weeks of the intervention as a pilot. They provided feedback through an in-person meeting with researchers regarding, for example, participant burden during the evaluations, the first coaching session, and usability of the wearable device and the STEP-IN online platform.

### Study population

The study enrolls adults with HFrEF. To be eligible, participants must meet all the inclusion criteria and none of the exclusion criteria listed in **Table 1**.

**Table 1.**
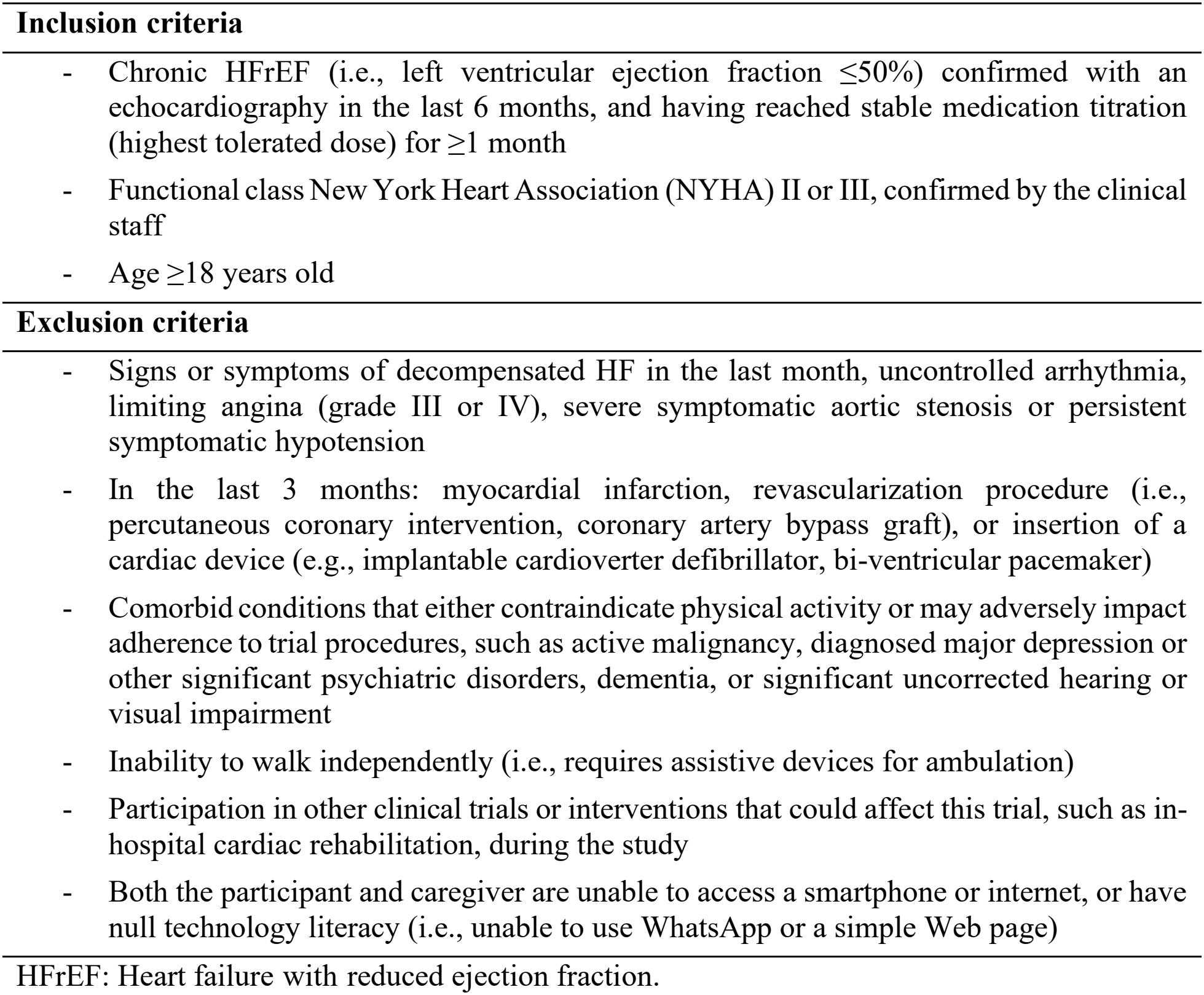
Eligibility criteria to participate in the STEP-IN trial.

| **Inclusion criteria** |
|---|
| - Chronic HFrEF (i.e., left ventricular ejection fraction ≤50%) confirmed with an echocardiography in the last 6 months, and having reached stable medication titration (highest tolerated dose) for ≥1 month<br>- Functional class New York Heart Association (NYHA) II or III, confirmed by the clinical staff<br>- Age ≥18 years old |
| **Exclusion criteria** |
| - Signs or symptoms of decompensated HF in the last month, uncontrolled arrhythmia, limiting angina (grade III or IV), severe symptomatic aortic stenosis or persistent symptomatic hypotension<br>- In the last 3 months: myocardial infarction, revascularization procedure (i.e., percutaneous coronary intervention, coronary artery bypass graft), or insertion of a cardiac device (e.g., implantable cardioverter defibrillator, bi-ventricular pacemaker)<br>- Comorbid conditions that either contraindicate physical activity or may adversely impact adherence to trial procedures, such as active malignancy, diagnosed major depression or other significant psychiatric disorders, dementia, or significant uncorrected hearing or visual impairment<br>- Inability to walk independently (i.e., requires assistive devices for ambulation)<br>- Participation in other clinical trials or interventions that could affect this trial, such as in-hospital cardiac rehabilitation, during the study<br>- Both the participant and caregiver are unable to access a smartphone or internet, or have null technology literacy (i.e., unable to use WhatsApp or a simple Web page) |

HFrEF: Heart failure with reduced ejection fraction.

### Sample size and power calculations

The sample size was calculated for the primary constrained longitudinal data analysis using the approach described by Lu et al. [38]. Assuming a 30-m between-group difference in 6MWT distance at 9 months, a follow-up standard deviation of 85 m, a baseline-to-follow-up correlation of 0.75, 90% power, a two-sided *α* of 0.05, and 80% retention, 188 participants (94 per group) were required [16, 39–41]. The final recruitment target was rounded to 200 participants (100 per group) to provide a safety margin for statistical power (e.g., in case a slightly smaller effect size is obtained). A more detailed description of the sample and power calculation, and the evidence supporting each of these calculation parameters and sensitivity analyses under alternative plausible scenarios are provided in **supplementary material 3**. An independent biostatistics consultant provided guidance and verified the final methods and calculations (Marcos Rodríguez Fernández, from Maxima Consultoria). The R code used for the sample size calculations is publicly available at https://github.com/STEPIN-PROJECT.

### Study procedures

#### Recruitment and screening

The recruitment of participants is conducted from the HF units of two public hospitals in Granada, Spain (*Hospital Universitario Virgen de las Nieves* and *Hospital Universitario Clínico San Cecilio*) and one in Motril, Spain (*Hospital Santa Ana*). We anticipate a recruitment distribution in which approximately 80% of the sample (160 participants, 40% + 40% from each hospital) will be recruited from the hospitals in Granada city and 20% (40 participants) from Motril, yet deviations in this distribution are expected.

Clinical staff working in the HF units approach potentially eligible patients during their routine visits and check the eligibility of those who are interested by filling in an online form using the REDCap® software [42]. Research staff then explain the study procedures in detail through a follow-up phone call. We will report the flow of potential participants through the enrollment, allocation, follow-up and analysis phases, including exclusions (with reasons), intervention discontinuation, study withdrawals and losses to follow-up (with reasons whenever available), to create a detailed CONSORT flow diagram for each study group [43]. Additionally, we plan to disaggregate the information in the flow diagram by sex as supplementary material, following the Sex and Gender Equity in Research (SAGER) guidelines [44]. Based on existing sex-specific data from Spain, HFrEF is more prevalent in males, with a male-to-female ratio of approximately 7:3 [45]. This is our recruitment ratio target as it would be representative of our study population.

Additional recruitment strategies may be considered if the recruitment rate is slow, such as contacting eligible patients who previously received care in the HF units, advertising the study in the community and using social media platforms, and recruiting from additional hospitals.

#### Baseline study visits

After the screening phase, participants are scheduled in waves for their first study visit, which takes place at their regular hospital for patients from Granada, and at San Cecilio Hospital for patients from Motril. Participants provide written informed consent once the study staff has explained the research project. They have their blood drawn by a qualified nurse in the hospital, which is processed and stored following standard procedures at the Andalusian Public Health System Biobank. Then, the participants have a comprehensive set of evaluations at the *Instituto Mixto Universitario Deporte y Salud* (iMUDS - Sport and Health University Research Institute) in Granada by trained personnel. Whenever possible, this visit takes place on the same day after the blood draw. In iMUDS, research staff collect anthropometric measures, after which they provide participants with a standardized breakfast without stimulants. Participants complete the KCCQ questionnaire and then a research staff measures their resting heart rate and blood pressure. Participants undergo several tests related to cognitive function, followed by gait speed, handgrip, 6MWT and 30-second sit-to-stand tests. Participants subsequently complete a range of questionnaires related to psychosocial, lifestyle, frailty, independence, sociodemographic and gender factors. All study-related questionnaires are completed using the REDCap® software. Participants are asked to wear a StepWatch (StepWatch 5™, Modus Health, LLC, Edmonds, WA) and a Matrix (Matrix, Parmay Health S.L., Madrid, Spain) accelerometer for 9 consecutive days. The relevant medical history and prescribed medications are retrieved by research staff from their medical records. Participants recruited from the hospitals in Granada also have an echocardiography assessment at their regular hospital. Finally, participants without contraindications for magnetic resonance imaging (MRI), such as cardiac devices, are invited for a neuroimaging evaluation at the Mind, Brain and Behavior Research Centre (CIMCYC) in Granada. The evaluation sessions are summarized in **Figure 2**.

**Figure 2.**
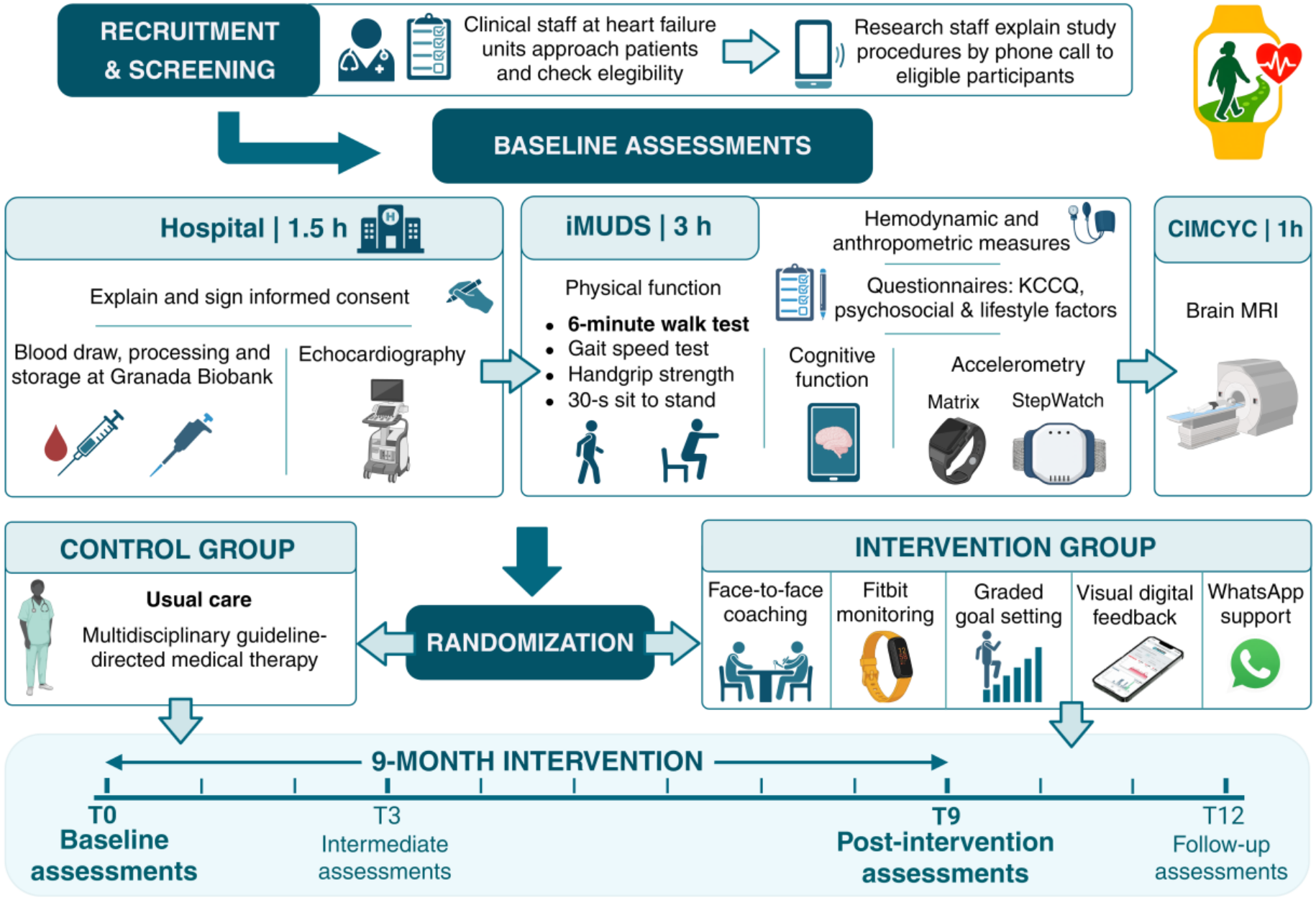
Participants flow in the STEP-IN trial. CIMCYC: Mind, Brain and Behavior Research Centre; iMUDS: Sport and Health University Research Institute; KCCQ: Kansas City Cardiomyopathy Questionnaire; MRI: Magnetic Resonance Imaging.

#### Randomization, allocation concealment and blinding

Once all baseline assessments are completed, participants are randomly assigned in a 1:1 ratio to the control or intervention group using stratified randomization by hospital site, age (<65 vs. ≥65 years) and sex (male vs. female). An independent randomization sequence was used for each stratum. To ensure allocation concealment, an investigator external to the study (MR-A) conducts the randomization of each participant by activating the randomization function in REDCap® that assigns participants according to the predefined randomization sequence. Following randomization, the study project manager receives an automated notification and communicates the group assignment to the relevant study personnel. Then, participants receive a phone call to inform them of the group assignment and next steps related to the study. The personnel enrolling participants and the investigator initiating allocation in REDCap cannot view upcoming assignments.

Research and clinical staff involved in the 3-, 9- and 12-month assessments are blinded to participants’ group allocation and cannot see the randomization instrument in REDCap®. Participants cannot be blinded to their group allocation given the nature of our PA intervention, as such, this RCT is single blind. If knowledge of group allocation is needed to guide clinical management after an adverse event, the project manager may disclose the participant’s assignment to their treating cardiologist. The person in charge of conducting the statistical analysis to test the efficacy of the intervention on the primary outcome will be blinded to the group allocation by masking the coding of the groups in the dataset.

#### Study groups

##### Control group: Usual care

Participants randomized to the control group receive usual care. Patients with HFrEF in Spain receive as usual care multidisciplinary guideline-directed medical therapy [2]. It encompasses optimized treatment titration, patient education and self-management strategies, nurse-led clinical assessments and medication adjustments, monitoring of patient outcomes and coordination with other specialties. The STEP-IN usual care also includes in-depth evaluations to measure the project outcomes at four time points, a closer interaction with researchers and clinicians during the study and an education pamphlet given to all participants with general advice on managing HF.

##### Intervention group: Usual care + step-based physical activity program

Participants randomized to the intervention group receive usual care plus a 9-month, individualized, digitally supported, remotely monitored, goal-oriented step-based PA intervention. The aim is to progressively increase participants’ daily step count and the minutes per day spent at a higher (≥80-120 steps/minute) step cadence. During the first 3 months, emphasis is placed on increasing daily step count, whereas from month 4 onwards cadence goals are also prescribed to progressively increase PA intensity. To reach these goals, the intervention integrates behavior change techniques [46] that have been shown to be effective in cardiovascular disease populations [47, 48] including: (1) three face-to-face coaching sessions with motivational interviewing, (2) wearable-based self-monitoring, (3) individualized and graded goal setting, (4) digital visual feedback and remote monitoring, and (5) communication and motivational support via WhatsApp. The main components of the STEP-IN PA intervention are summarized in **Figure 3**. The intervention is delivered by study staff with a background in nursing or exercise science and training in evidence-based behavior change techniques such as motivational interviewing.

**Figure 3.**
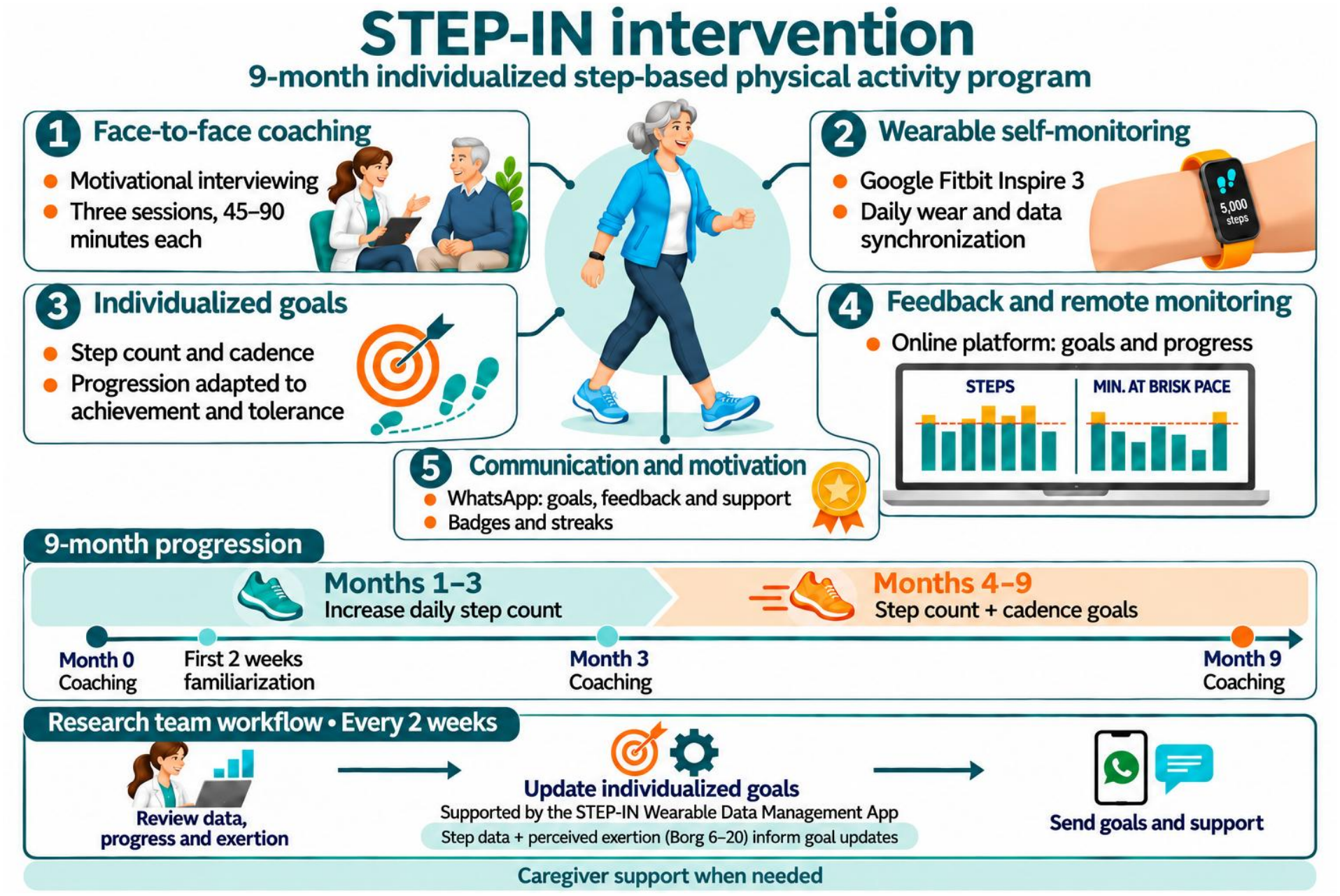
Main components and research team workflow of the STEP-IN intervention. The figure was created with assistance from OpenAI’s ChatGPT image-generation tool and reviewed and edited by the authors, who take responsibility for its accuracy and content.

## 1. Face-to-face coaching sessions

Participants in the intervention group attend three in person, individual, face-to-face behavioral coaching sessions at iMUDS: upon randomization, at the end of month 3 and at the end of month 9. Attendance to each session is documented. Each session lasts 45 to 90 minutes and consists of guided, person-centered conversations using motivational interviewing and open-ended questions to explore participants’ daily routines, motivations and barriers to engage in PA, and to co-develop individualized strategies to achieve step-based goals [24, 47–49]. To ensure consistency while allowing individual tailoring, sessions are guided by a standardized coaching manual (see https://github.com/STEPIN-PROJECT).

During the first coaching session, key topics are discussed related to: (i) knowledge (introduce PA and steps concepts; benefits of PA and risks of inactivity for cardiovascular health; PA and HF management), (ii) motivations and obstacles (reasons, facilitators and barriers to increase daily steps [25, 50]) and, (iii) planning, self-efficacy and monitoring (create a plan to increase steps; explore if-then scenarios; participant’s confidence to increase steps; discuss role of monitoring steps; explain the technology used to support the PA intervention). The 3-month coaching session focuses on reviewing the achievements of the past months and problem solving (evaluate step volume and intensity; discuss achievements, problems and solutions; re-adjust goals if needed). This session introduces new concepts related to PA intensity and step cadence, as from month 4 onward, participants are also encouraged to increase their time spent at a moderate-intensity step cadence. To help participants become familiar with different step cadences, they are advised to use a metronome, which is installed by the research staff on their mobile phones, and they receive music playlists at different beats per minute. The 9-month coaching session focuses on reviewing the main achievements during the intervention and educating participants about the importance of long-term PA maintenance (summary of step count and cadence over the 9 months; discuss achievements, problems and solutions; make concrete plans and strategies to support behavioural maintenance beyond the end of the intervention). Before the 9-month coaching session, the research team advice intervention participants on the benefits of continuing to self-monitor their PA with a wearable device to remain active long term. For those participants who decide to purchase a wearable device, research staff may help them set it up during the last coaching session.

## 2. Wearable-based self-monitoring

Participants in the intervention group are provided with a triaxial, wrist-worn activity tracker (Google Fitbit Inspire 3; Fitbit Inc., San Francisco, CA, USA). This device has been selected as a pragmatic monitoring tool because it is a simple step-oriented interface that may suit people with HFrEF. Fitbit devices have been widely used in validation and clinical research, and Fitbit-based interventions have led to increases in daily step count and moderate-to-vigorous PA [29, 51].

Participants are instructed to always wear the device on the non-dominant wrist for 9 months, except while charging it. They also receive guidance on device management in situations such as bathing or medical procedures. To set up the Google Fitbit device and synchronize the step data, a study-specific Gmail account is created for each participant, who then uses their smartphone to download the Google Health (Fitbit) app and synchronize Fitbit-recorded data via Bluetooth. Research staff who are not blinded to participants’ group allocation assist in this process. In exceptional cases in which neither the participant nor their family members’ phones are compatible with this app, a suitable mobile phone may be lent to the participant for the 9-month intervention period.

Although Google Fitbit has several lifestyle-related features, we focus only on daily step counts, cadence-related metrics, and heart rate data to deliver the intervention and verify whether participants are wearing the device. Participants can directly view their step counts, heart rate, distance travelled (km) and calories burned on the Google Fitbit display. To minimize exposure to other stimuli, research staff set up the Google Fitbit so that notifications, activity reminders, and messages unrelated to the intervention are disabled.

## 3. Individualized and graded goal setting

Individualized step goals are prescribed and updated every two weeks based on the Google Fitbit step data and on participants’ perceived effort, which is measured with the 6-20 Borg Scale [52] via WhatsApp. Specifically, the median step count for each two-week period is calculated using valid days only. A valid day is defined as a day with at least 8 hours (480 minutes) of heart rate data, allowing gaps of up to 90 consecutive minutes within periods of recorded heart rate, and a minimum of 500 steps accumulated during the day (**see suppl. 4**). At least seven valid days within the two-week window are required to prescribe a new step goal. This approach was chosen to capture habitual activity under free-living conditions while reducing the influence of day-to-day variability [53].

### Step count

During the first three months of the intervention, the primary focus is to progressively increase daily step count to increase participants’ PA levels and support the formation of a habit [54, 55]. Participants start with a two-week familiarization period, during which they are instructed to maintain their usual routine. The first step-count goal is then set as a 5% increase relative to the median daily step count calculated over this two-week period.

### Step-count progression

As a general rule, if a participant meets the step goal and tolerates the activity well, a 5% increase is applied relative to the median number of steps achieved during the preceding two weeks. Goal attainment is defined as achieving at least a 4% increase. Whenever a participant is unable to reach the goal, or less than seven valid days are available, the same step goal is maintained for the following two weeks. From months 4 to 9, the biweekly step-count progression continues until the participant reaches an increase of 5,000 steps/day relative to their baseline step count. Then, subsequent step count goals focus on maintaining the attained levels for the rest of the intervention.

### Step cadence

During months 4 to 9 of the intervention, the primary focus is to progressively increase minutes/day spent at an individualized cadence threshold to encourage participants to accumulate a sufficient exercise dose by moving within the range of moderate-intensity PA. Step cadence goals are prescribed using the median daily minutes accumulated at predefined cadence thresholds, calculated over two-week periods. The initial step-cadence goal is based on the cadence achieved by each participant during weeks 11-12. Depending on the cadence level and the amount of time spent at that level, subsequent step-cadence goals target a specified number of minutes per day at ≥80, ≥90, ≥100, ≥110 or 120 steps per minute (**see suppl. 5**) [56, 57].

### Step-cadence progression

If a participant meets the step-cadence goal and tolerates the activity well, an absolute increment of 5 additional minutes per day (rounded to the nearest multiple of 5) at the same cadence is prescribed every two weeks. Alternatively, the target cadence may be increased (e.g., from ≥90 to ≥100 steps/min). Predefined criteria are used to determine goal attainment and subsequent progression (**see suppl. 5**). If the goal is not achieved or less than seven valid days are available, the same cadence goal is maintained for the following two weeks.

The individualization of each participant’s progression is a major pilar of the STEP-IN intervention. For both step count and step cadence, goal setting may be adjusted in certain circumstances, such as: (i) the rating of perceived exertion is ≥15 points (since the intervention targets mostly moderate-intensity PA, and surpassing this number may reflect that the participant is not tolerating well the activity); (ii) the prescribed goal is substantially exceeded; or, (iii) the participant repeatedly fails to meet the goal. In these situations, the intervention team contacts the participant to explore relevant contextual factors, such as temporary changes in their routine (e.g., travelling), time constraints, motivation, weather conditions, or significant changes to their health. Based on this information, the intervention team determines the most appropriate progression for the next two weeks. Finally, if a participant experiences an adverse event, discussions with the clinical team determine whether the PA program should be interrupted or reduced, temporarily or permanently.

## 4. Digital visual feedback and remote monitoring

Participants receive visual feedback on their step goals and progress in Spanish by accessing a secure web-based platform designed to monitor, visualize and manage wearable-derived PA data. Initially, this feedback was provided through the Healthy Chronos platform (Healthy Chronos, Healthy Information Solutions B.V., Leiden, The Netherlands), which was linked to each participant’s Google Fitbit account, enabling wearable-derived step data to be automatically uploaded to the platform every 15 minutes via Bluetooth. However, due to the Google acquisition of Fitbit, the Fitbit API stopped working by the end of October 2026, and Healthy Chronos could no longer access Google Fitbit data. Since this was anticipated, the research team (JHM) specifically developed the STEP-IN online platform within the new Google system for Fitbit. This new platform is linked to the study-specific Google account created for each participant, enabling access to step count and heart rate data recorded by their Google Fitbit device, with the same functionality as the previous platform. Participants who were conducting the intervention when this change occurred where transitioned to the new platform (assisted by phone or in person) within a week. This platform transition did not alter the intervention goals, feedback content or remote monitoring procedures.

To facilitate access, during the first coaching session the study staff create a shortcut to the STEP-IN online platform on the home screen of the participant’s smartphone. Participants see their goals and progress on step count and cadence by accessing two simple graphs (**see Figure 4**). They can also view daily whether the goal is achieved. This component is intended to support self-monitoring by making the behavior visible and trackable over time. For the first three months, only the step count/day figure is visible, since participants only receive step count goals. From months four to nine, both figures are visible since participants receive one goal related to step count/day and another goal related to step cadence.

**Figure 4.**
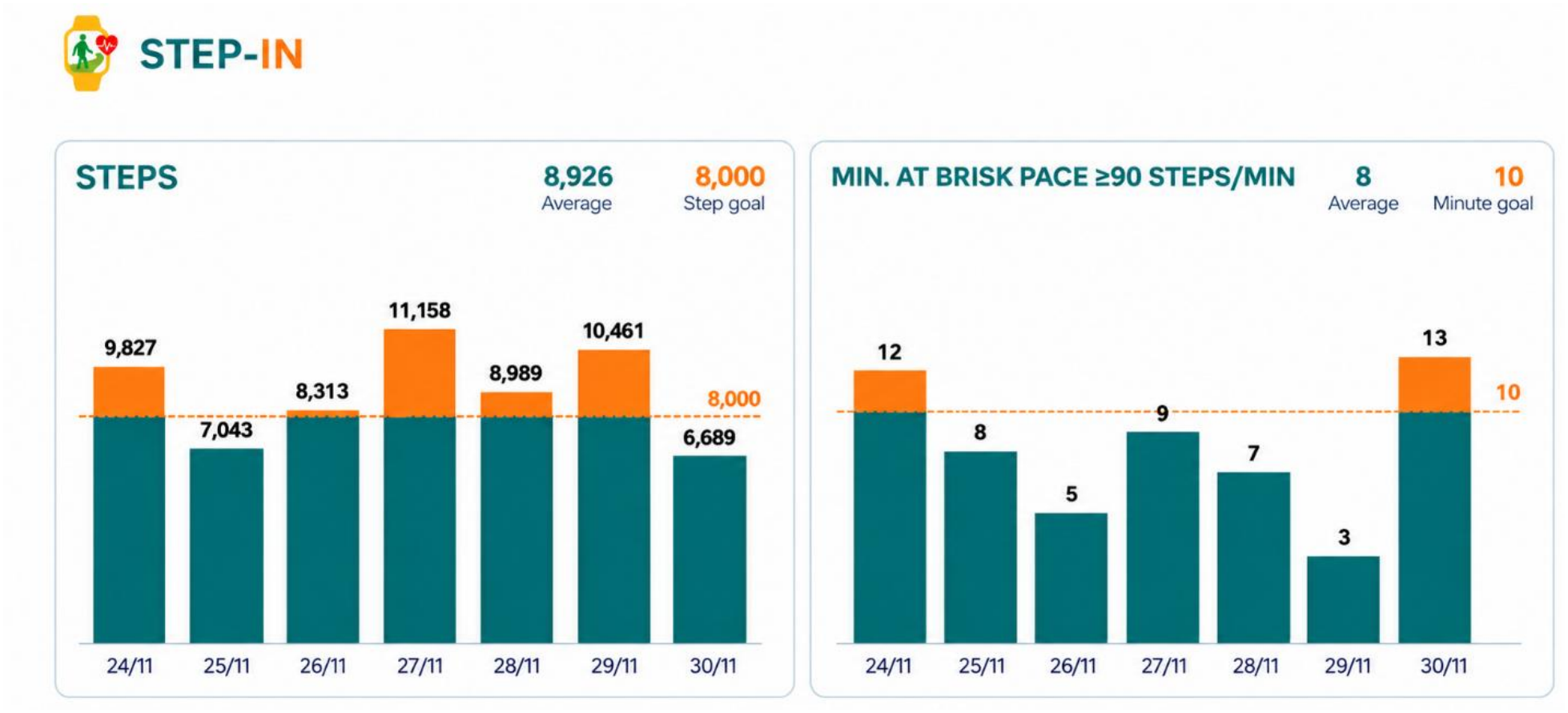
Example of the STEP-IN online platform display showing a participant’s step-count and step-cadence goals and progression.

Researchers monitor participants remotely by accessing their data and graphs (e.g., verification that data is being recorded and synchronized). Further, researchers download the step data from the STEP-IN online platform every two weeks to calculate whether participants have met the goal and update the upcoming individualized goal. This calculation is operationalized using the STEP-IN Wearable Data Management App (https://github.com/PROFITH/stepinWearable), a custom open-source (GPL-3.0 license) R/Shiny application specifically developed by the research team (JHM, EJBM) for the STEP-IN study to support the processing, visualization and management of wearable-derived data (**see suppl. 6**). The application provides a standardized interface for researchers to implement the biweekly intervention workflow, ensuring that individualized step count and cadence goals are updated consistently across participants and timepoints.

## 5. Communication and motivational support via WhatsApp

Based on participants’ Google Fitbit step data and reported exertion, each participant receives a standardized WhatsApp message informing them of their updated step goal for the upcoming two weeks. Additionally, to enhance participants’ engagement, two motivational components are sent individually via WhatsApp as participants reach certain pre-specified conditions, including streak-based messages and motivational badges (**see suppl. 7**). Participants can reply to these messages with any questions or concerns. The research team responds to each inquiry individually, providing tailored support. There may be instances in which a participant may require support beyond WhatsApp messages, for instance, when participants have technical difficulties synchronizing their data that cannot be resolved by following the text instructions. In such cases, participants receive a phone call and, ultimately, they may visit the research center in person. If a participant does not meet several goals in a row, they receive a phone call from the intervention team to discuss possible solutions to the difficulties encountered.

### Caregiver involvement

Depending on the digital literacy and level of independence of the participant, caregivers may support them during the study and intervention. For instance, if an intervention participant does not have a smartphone compatible with Google Fitbit, the Google Health application can be installed on the smartphone of a cohabiting family member or caregiver. For intervention participants without WhatsApp, all intervention-related communications are sent to the caregiver, including the biweekly step goals, motivational badges and participant-reported scales. Caregivers are asked to share this information with the participant every two weeks and to complete the questionnaires together with the participant.

### Summary of STEP-IN’s Software and Digital Infrastructure

The STEP-IN intervention relies on an integrated software ecosystem to enable continuous remote tracking, automated goal assignment, and participant communication:

• **Data capture:** Continuous steps and PA data are captured via Google Fitbit wearables.

Proprietary algorithms by Google Fitbit are used to detect steps and estimate heart rate from the photoplethysmography signal.

• **Data extraction and participant interface:** Remote data extraction and daily participant visualizations are handled via the STEP-IN online platform.

• **Decision-making engine:** Extracted step metrics are processed using the STEP-IN Wearable Data Management App, which executes automated, rule-based clinical algorithms to evaluate compliance and assists in the determination of biweekly progressive step volume and cadence goals.

• **Participant communication:** Personalized goals, motivational reinforcement and self-reported exertion metrics are delivered directly to participants via WhatsApp.

#### Month 3 study visits

All participants undergo a set of evaluations in iMUDS three months after their randomization. Participants perform a 6MWT and complete the KCCQ. They are provided with a StepWatch and Matrix accelerometer to be worn for 9 days. All participants complete a questionnaire to report any adverse events experienced during the preceding months. After the evaluations, participants who are in the intervention group receive the second face-to-face coaching session.

#### Month 9 study visits

Nine months after their randomization, participants repeat all the evaluations completed at baseline. All participants complete a questionnaire to report any adverse events experienced during the preceding months. In addition, participants who are in the intervention group receive the third face-to-face coaching session to facilitate long-term PA maintenance.

#### Month 12 study visits

All participants undergo a set of evaluations in iMUDS 12 months after their randomization. Participants perform a 6MWT and complete the KCCQ. They are provided with a StepWatch and Matrix accelerometer to be worn for 9 days. All participants complete a questionnaire to report any adverse events experienced during the preceding months. Further, participants receive a detailed report summarizing the individual result obtained in some of the evaluations performed at baseline and 9-months, with explanations and lifestyle recommendations to maintain or improve their health (see https://github.com/STEPIN-PROJECT).

For the month-3, -9 and -12 evaluations participants are instructed not to reveal their allocated group to the evaluators, and those in the PA intervention group to remove the Google Fitbit device before entering the center. All coaching sessions are delivered by unblinded research staff.

#### Participant retention and discontinuation

Several metrics are collected to properly capture participant flow, intervention discontinuation and follow-up assessment completion, including reasons (when available), and will be included in the CONSORT flow diagram [43]. Intervention discontinuation is defined as the permanent cessation of the PA intervention before its scheduled completion at month 9, and is distinguished from temporary intervention suspensions. Participants whose intervention is suspended or discontinued are encouraged to complete all scheduled follow-up assessments, regardless of their adherence to the intervention. However, if an adverse event or other new clinical condition makes certain assessments unsafe, participants are not scheduled for those specific assessments but are still invited to complete all other assessments deemed clinically safe. If a participant receives a new diagnosis that renders them ineligible for the trial according to the eligibility criteria, they are considered ineligible for continued participation and not invited to subsequent study visits.

Several strategies are implemented to enhance participant retention. For instance, participants receive instructions and reminders before each study visit, and study staff are available through two dedicated phone numbers to answer participants’ questions and address any concerns. Participants who miss scheduled follow-up assessments are contacted to encourage their continued participation in the study. Loss to follow-up refers to participants for whom follow-up information cannot be obtained despite multiple contact attempts. Missing an assessment at a given time point does not automatically imply permanent loss to follow-up, and participants remain eligible for subsequent assessments. Reasons for loss to follow-up are documented whenever available.

Assessment completion will be reported separately at months 3, 9 and 12. Given that the primary endpoint is assessed at month 9, particular emphasis will be placed on the availability of valid 6MWT data at this time point. The number and proportion of randomized participants with available 6MWT data at month 9 will be reported for each study group, together with reasons for missing data whenever available.

#### Study outcomes

The primary, secondary and tertiary outcomes, the assessment instruments and the data collection time points are summarized in **Table 2**. All assessors receive standardized training in the study procedures and assessment protocols to ensure consistency, accuracy and quality of data collection across participants and time points. Regular quality checks are conducted to enhance data completeness and accuracy. Further, the standardized operating procedures followed for data collection will be made available at https://github.com/STEPIN-PROJECT.

**Table 2.** STEP-IN outcomes, instruments and time points of data collection.

| **Outcomes** | **Tool** | **T0** | **T3** | **T9** | **T12** |
|---|---|---|---|---|---|
| **PRIMARY OUTCOME** |  |  |  |  |  |
| Functional capacity | 6-minute walk test* | x | x | x | x |
| **SECONDARY OUTCOMES** |  |  |  |  |  |
| Heart failure-related symptoms and limitations | Kansas City Cardiomyopathy Questionnaire – Clinical Summary Scale | x | x | x | x |
| Systemic inflammation (hs-CRP as main interest) | Blood samples | x |  | x |  |
| Steps metrics | StepWatch accelerometer | x | x | x | x |
| 24-hour movement behaviors | Matrix activity monitor | x | x | x | x |
| **TERTIARY OUTCOMES** |  |  |  |  |  |
| **Biological samples** |  |  |  |  |  |
| Heart failure prognosis markers | Blood samples | x |  | x |  |
| Neurology-related biomarkers | Blood samples | x |  | x |  |
| Cardiometabolic biomarkers | Blood samples | x |  | x |  |
| Genome-wide genotyping | Blood samples using validated polygenic scores | x |  |  |  |
| Transcriptomics and epigenomics | Blood samples based on RNA and DNA methylation | x |  | x |  |
| **Participant-reported outcomes** |  |  |  |  |  |
| Other heart failure-related perceptions | Other subscales of the Kansas City Cardiomyopathy Questionnaire | x | x | x | x |
| Anxiety | Hospital Anxiety and Depression Scale | x |  | x |  |
| Depression | Hospital Anxiety and Depression Scale | x |  | x |  |
| Memory decline | Subjective Memory Decline scale | x |  | x |  |
| Stress | Perceived Stress Scale | x |  | x |  |
| Loneliness | UCLA Loneliness Scale | x |  | x |  |
| Social support | Multidimensional Scale of Perceived Social Support | x |  | x |  |
| Self-esteem | Rosenberg Self-Esteem Scale | x |  | x |  |
| Lifestyle | Questions related to sedentary and physical activity behavior, diet, nicotine exposure, sleep and alcohol intake | x |  | x |  |
| Independence in basic activities of daily living | Barthel Index | x |  | x |  |
| Independence in instrumental activities of daily living | Lawton and Brody Scale | x |  | x |  |
| **Cognitive function** |  |  |  |  |  |
| General cognition | Montreal Cognitive Assessment test [Total correct raw score] | x |  | x |  |
| Processing speed | Trail Making Test Part A [Time part A], Digit Symbol Substitution Test [Total correct raw score] | x |  | x |  |
| Executive function and attentional/inhibitory control | Trail Making Test Part B [Time part B]<br>Dimensional Change Card Sort and Flanker test [Computed score**] | x |  | x |  |
| Episodic memory | Montreal Cognitive Assessment test [Multiple choice cue]<br>Picture Sequence Memory Test [Raw score] | x |  | x |  |
| **Brain structure and function** |  |  |  |  |  |
| Brain volume, brain area, brain shapes and cortical thickness | MRI using a T1-weighted Magnetization-Prepared Rapid Acquisition Gradient Echo (MPRAGE) structural sequence | x |  | x |  |
| Brain functional connectivity | Resting-state functional MRI using a multiband echo-planar imaging (EPI) sequence to measure blood oxygen level–dependent (BOLD) signal fluctuations. | x |  | x |  |
| White matter and gray matter microstructure | Diffusion-weighted MRI | x |  | x |  |
| White matter hyperintensities | 3D T2-weighted Turbo Spin Echo (TSE) Fluid-Attenuated Inversion Recovery (FLAIR) MRI | x |  | x |  |
| Cerebral blood flow | 3D turbo gradient spin echo-pseudo continuous arterial spin labeling (TGSE-pCASL) MRI | x |  | x |  |
| Blood-brain barrier permeability | 3D diffusion-prepared arterial spin labelled perfusion MRI | x |  | x |  |
| **Physical function and frailty** |  |  |  |  |  |
| Handgrip strength | Handheld dynamometer | x |  | x |  |
| Lower-body functional strength | 30-second sit-to-stand test | x |  | x |  |
| Usual gait speed | 4.57m usual-pace gait speed test | x |  | x |  |
| Frailty score | Fried Frailty Scale | x |  | x |  |
| **Cardiac structure and function** |  |  |  |  |  |
| Biventricular function | Echocardiography | x |  | x |  |
| Cardiac diastolic function | Echocardiography | x |  | x |  |
| Cardiac dimensions | Echocardiography | x |  | x |  |
| Myocardial deformation | Echocardiography | x |  | x |  |
| Valvular function and cardiac hemodynamics | Echocardiography | x |  | x |  |
| **Hemodynamic and anthropometric measures** |  |  |  |  |  |
| Resting blood pressure and heart rate | Measured with an automated monitor | x |  | x |  |
| Body mass, height and body mass index | Measured with a SECA height and weight scale | x |  | x |  |
| Waist circumference | Measured with a Lufkin tape | x |  | x |  |
| Leg length | Measured with a Lufkin tape | x |  |  |  |
| Estimated cardiovascular health | Life’s Essential 8 score | x |  | x |  |
| **Clinical outcomes** |  |  |  |  |  |
| NYHA class | Reported by the responsible cardiologist | x |  | x |  |
| Worsening heart failure | Questionnaire and medical records |  | x | x | x |
| Hospitalization*** | Questionnaire and medical records |  | x | x | x |
| Major adverse cardiovascular events*** | Questionnaire and medical records |  | x | x | x |
| Mortality*** | Medical records and National Death Registry |  | x | x | x |
| **DESCRIPTIVES OR COVARIATES FOR ANALYSES** |  |  |  |  |  |
| Sociodemographic and gender-related factors | Questionnaire | x |  |  |  |
| Comorbidities and medical history | Medical records | x |  |  |  |
| Medication | Medical records | x |  | x |  |
| Estimated mortality risk | MAGGIC risk score | x |  |  |  |

hs-CRP: high-sensitivity C-reactive protein; MAGGIC: Meta-Analysis Global Group In Chronic heart failure; MRI: Magnetic Resonance Imaging; NYHA: New York Heart Association; UCLA: University of California, Los Angeles. \*The primary analysis on the primary outcome will investigate the change from baseline to month 9, whereas data from months 3 and 12 will be considered in secondary analyses. The same applies to the other secondary outcomes assessed at 4 time-points. \*\*Computed Score combines accuracy and reaction time (0-10). \*\*\* These outcomes are also measured 5 and 10 years after the study.

##### Primary Outcome Measure

<u>Change from baseline to 9 months in functional capacity measured with a 6-minute walk test</u> (6MWT). This test has important prognostic value, is valid, practical and widely used in clinical practice, thus enhancing the transfer and generalizability of our results. In patients with HF, 6MWT distance highly correlates with V̇O_2_peak (r=0.94) [58] and it has high test-retest reliability (intraclass correlation coefficient, ICC=0.90) [59]. Similarly, in outpatient cardiac rehabilitation, the 6MWT has been shown to detect change in clinical status over time [60].

Patients are instructed to walk as far as possible for 6 minutes, without running or jogging [61]. Standardized encouragement is provided every minute during the test. Vital signs (i.e., heart rate, blood pressure and oxygen saturation), symptoms and patients’ ratings of dyspnea and perceived exertion using the Borg Scale are monitored before and following the test. Total walking distance is recorded in meters (m). Walking a longer distance denotes better functional capacity. There is currently no internationally accepted consensus on what is the minimal clinically important difference for the 6MWT in patients with HF, ranging from 5 to 50m, depending on the outcome associated [16, 39–41].

Functional capacity is assessed at baseline, and 3, 9 and 12 months after randomization in all participants.

##### Secondary Outcome Measures

<u>Change from baseline to 9 months in patient-perceived HF-related symptoms and limitations</u> measured with the Kansas City Cardiomyopathy Questionnaire - Clinical Summary Scale (KCCQ-CSS) [62]. KCCQ is a 23-item participant-administered questionnaire which assesses patient’s perceptions of 7 domains over the previous two weeks, including symptom frequency, burden, stability, physical limitations, social limitations, QoL, and self-efficacy about managing their HF. Items use Likert-type scales and domain scores range from 0 to 100. Higher scores denote a better clinical status. An increase of ≥5 points is considered clinically important, as every 5-point increase is associated with a 10% lower relative risk of clinical adverse events [63].

The KCCQ yields several summary scores. The main score of interest is the <u>Clinical Summary Scale</u>, which combines symptom domains and functional limitations, which we expect can significantly improve by engaging in regular PA. KCCQ and its subscales have strong psychometric properties, with high internal consistency (Cronbach’s alpha=0.70-0.96), good test-retest reliability (ICC>0.7 for all KCCQ scores), sensitivity to detect change (namely responsiveness), and moderate-to-strong correlations with domains of other validated questionnaires (Short Form 36 Health Survey, Minnesota Living with Heart Failure Questionnaire) and the 6MWT [62, 64, 65].

All participants complete the KCCQ at baseline, and 3, 9 and 12 months after randomization.

Change from baseline to 9 months in blood-based inflammatory biomarkers, with high-sensitivity C-reactive protein (hs-CRP) as the main marker for changes in systemic inflammation [66, 67], and additional pro- and anti-inflammatory markers, such as Interleukin-6 (IL-6), Tumor Necrosis Factor-alpha (TNF-α), Interleukin-1 beta (IL-1β), Interleukin-10 (IL-10), and Interleukin-1 Receptor Antagonist (IL-RA) [68, 69].

Blood biomarker concentrations are measured at baseline and 9 months after randomization in all participants. The study nurse draws fasting blood samples in the morning. Part of the blood samples obtained from each participant are processed directly at each hospital. The remaining samples are aliquoted and stored in the Granada node of the Andalusian Public Health System Biobank to be analyzed upon study completion. Plasma, serum and erythrocyte aliquots are stored at -80°C and buffy coat aliquots at -196°C. Blood work is considered standard care in patients with HFrEF [2]. A total of 4 ethylenediaminetetraacetic acid (EDTA), 1 citrate, 2 serum and 1 PAXGENE tubes are collected per participant visit.

<u>Change from baseline to the last intervention weeks in steps metrics</u>, including total counts of steps/day, peak cadence, and time spent at light-, moderate- and vigorous-intensity step cadence [56, 70], as measured by the gold-standard method in free-living conditions, the StepWatch accelerometer. StepWatch (StepWatch 5™, Modus Health, LLC, Edmonds, WA) is a compact (42 x 49 x 13 mm), lightweight ankle-worn accelerometer for step monitoring. The device is set up and calibrated using the Modus RE app (Modus Research App Reference Guide for Users, version 2.8, 2025). StepWatch has been validated across various populations, including older adults and patients with cardiovascular disease, outperforming alternative devices such as ActiGraph and Yamax Digi-Walker [71, 72]. In free-living conditions, the StepWatch step count validity ranges from 0.83 to 0.98, maintaining superior precision at lower gait speeds [73, 74]. High correlations (r=0.80 to 0.90, p<0.001) with the 6MWT confirm its reliability for assessing PA in rehabilitation and research settings [75]. The workflow of the StepWatch data analysis is operationalized through the STEP-IN Wearable Data Management App, which allows the researchers to preprocess files and visualize data to perform quality checks (**see suppl. 6**).

<u>Change from baseline to the last intervention weeks in 24-hour movement behaviors</u>, including PA (primary behavior of interest), sedentary, and sleep metrics, as measured by the Matrix activity monitor (Matrix, Parmay Health S.L., Madrid, Spain). This research-grade, wrist-worn wearable integrates a high-precision triaxial accelerometer and gyroscope for capturing movement across three dimensions. It also includes sensors for monitoring heart rate, skin and ambient temperature. Matrix has been implemented in large-scale international epidemiological studies [76–78]. A major novelty of using this device is that we plan to continuously measure participant’s heart rate, as an alternative method to estimate PA metrics, and also in combination with the accelerometry data [79]. The workflow of the Matrix data analysis is operationalized through the STEP-IN Wearable Data Management App (**see suppl. 6**).

Steps metrics and 24-hour movement behaviors are assessed at baseline, 3 months, within the last two weeks of the intervention and 12 months after randomization in all participants for 9 days.

##### Tertiary Outcome Measures

###### Additional blood-based biomarkers

change from baseline to 9 months in biomarkers related to HF prognosis (e.g., natriuretic peptides), brain and cardiometabolic health (e.g., neurotrophic and growth factors, amyloid and tau isoforms, lipids and glucose profiles). Additionally, we will remain open to assessing novel blood biomarkers related to heart and brain health that may emerge during the study period. Blood biomarker concentrations are measured at baseline and 9-month follow-up in all participants as explained in the inflammatory biomarkers section.

###### Additional HF-related patient perceptions

change from baseline to 9 months in additional scales from the KCCQ, such as the KCCQ Overall Summary Scale (combines symptom, physical limitations, social limitations, and QoL domains) and the Self-efficacy Scale, as well as the individual domains. All participants complete the KCCQ at baseline, and 3, 9 and 12 months.

###### Cognitive function

change from baseline to 9 months in: (i) *general cognition* assessed by the Montreal Cognitive Assessment (MoCA) total score (1-30 [80]), where higher scores indicate better global cognitive performance; (ii) *processing speed* measured by the Trail Making Test Part A (TMT-A) [81], where shorter completion times indicate better performance, and the Digit Symbol Substitution Test (DSST) [82], defined as the total number of correct responses within the time limit (120 sec); (iii) *executive function* and *attentional/inhibitory control* measured by the Trail Making Test Part B (TMT-B), where shorter completion times indicate better performance; the Dimensional Change Card Sort (DCCS) and the Flanker test [83], both measured by computed scores, with higher scores indicating better overall performance, integrating accuracy and reaction time; (iv) *episodic memory*, measured by the free recall item of the MoCA, and the Picture Sequence Memory Test (PSMT) [83], with raw scores indicating memory performance. Cognitive testing is conducted using paper-based tasks and iPad-administered tasks from the NIH Toolbox in all participants at baseline and 9 months after randomization.

###### Brain imaging

change from baseline to 9 months in brain structure and functional outcomes, including brain volume and area, cortical thickness, brain shapes, white matter microstructure and hyperintensities, cerebral blood flow and blood-brain barrier (BBB) permeability. Participants are asked to follow standardized pre-testing guidelines. A technician from the CIMCYC sets up and supervises the MRI sequences (**see suppl. 8**), which are acquired using a research-dedicated MRI scan (3.0 T Siemens Magnetom Prisma Fit scanner, Siemens Medical Solutions, Erlangen, Germany).

Only participants without contraindications for MRI undergo the brain imaging assessment at baseline and 9 months. Cardiac devices are common among patients with HFrEF [14] and may be contraindicated for MRI. We chose not to exclude participants with devices from the trial so that our sample would be representative of the HFrEF population and because MRI is a tertiary measure. Since we are interested in learning about the heart-brain link and how PA may impact brain structure and function in patients with HF [84, 85], a subsample of participants who are eligible for MRI undergo this evaluation (estimation: < 50% of the total sample).

###### Physical function and frailty

change from baseline to 9 months in measures of physical function and frailty. The handgrip, 30-second sit-to-stand and gait speed tests are simple, valid measures of muscular strength and physical performance, thereby reflecting the ability to do activities of daily living and risk of falls [86]. These tests are reliable and responsive to cardiac rehabilitation programs [87].

For the handgrip test, participants are instructed to “squeeze the handle as hard as possible for at least 2 seconds” with the arm fully extended and while they stand with their feet shoulder width apart. This is repeated twice in each hand. For the 30-second sit-to-stand test, participants are asked to stand up and sit down from a chair with their arms crossed over their chest as quickly as possible for 30 seconds. Gait speed is assessed by timing a usual-pace 4.67-meter walk. The 30-second sit-to-stand and gait speed tests are performed in duplicate.

The Fried Frailty Scale is used to identify participants who are frail or at risk based on the Fried phenotype criteria, which considers: unintentional weight loss, self-reported exhaustion, low PA levels, weakness (grip strength) and slow gait speed [88]. The first three items are self-reported by participants and the latter are measured. Each frailty criterion is scored as 1 if met or 0 if unmet. The sum is used to classify the participant as: frail: ≥3/5 criteria met; prefrail: 1-2/5 criteria met, or robust: 0 criteria met. All participants complete the physical function and frailty assessments at baseline and 9 months after randomization.

###### Cardiac function

change from baseline to 9 months in resting ultrasound echocardiography outcomes, including: (i) biventricular function, with markers such as 2d biplane Simpson and 3d ejection fraction; (ii) cardiac dimensions and diastolic function, with markers such as E/e’ ratio, left atrial strain and right atrial strain; (iii) myocardial deformation, assessed by 2D speckle-tracking global longitudinal strain, right ventricular longitudinal strain, and myocardial work; and, (iv) pulmonary pressure and right caval pressure estimated to monitor changes in filling or pulmonary pressure induced by exercise [89–91]. A General Electric Vivid E95 echocardiograph equipped with a 1.5-4.6 MHz matrix sector probe is used. Due to logistic constraints, only participants recruited from the hospitals in Granada undergo this echocardiography assessment. All echocardiographic measurements performed at baseline and 9 months are analyzed by an experienced echocardiographer blinded to time point and group allocation (**see suppl. 9**). Image analyses are performed using Centricity Cardio Workflow software (version 6.0). Intra- and interobserver reproducibility is assessed for selected echocardiographic parameters and reported using appropriate reliability metrics, such as intraclass correlation coefficients (ICCs).

###### Hemodynamic and anthropometric measures

change from baseline to 9 months in resting blood pressure and heart rate, body mass, body mass index and waist circumference. Resting blood pressure and heart rate are collected with an automated monitor (Omron M3, Intellisense, OMRON Healthcare Europe, Spain). Participants remain seated for 5 minutes and are asked to keep both feet flat on the ground without crossing their legs. Body mass is measured using a SECA scale to the nearest 0.1 kg, height using a SECA height measuring system to the nearest 0.1 cm, and body mass index is calculated (kg/m^2^). Waist circumference is measured at the midpoint between the lower border of the rib cage and the iliac crest using a Lufkin tape measure to the nearest 0.1 cm. All participants complete hemodynamic and anthropometric measures in duplicate following standardized procedures [92] at baseline and 9 months after randomization. At baseline only, leg length is measured bilaterally with a Lufkin tape measure from the anterior superior iliac spine to the medial malleolus in the supine position, to the nearest 0.1 cm, using two measurements per leg that agree within 0.3 cm [93].

###### Estimated cardiovascular health

change from baseline to 9 months in Life’s Essential 8 scores (total, health factors and health behaviors). Life’s Essential 8 is a framework proposed by the American Heart Association to promote cardiovascular health, including health factors (body mass index, blood lipids, blood glucose and blood pressure) and health behaviors (PA, diet, nicotine exposure and sleep health). The unweighted average of all components yields a 0-to-100-point score [94]. All participants complete at baseline and 9 months after randomization lifestyle-related questions regarding diet (e.g., Mediterranean Diet Adherence Screener questionnaire), nicotine exposure and alcohol intake; accelerometry-derived data is used for PA and sleep health.

###### Anxiety and depression

change from baseline to 9 months in patient-reported symptoms of anxiety and depression over the previous week, measured with the 14-item Hospital Anxiety and Depression Scale (HADS) [95]. Each item is rated on a 4-point scale. It yields separate anxiety and depression scores which range from 0-21 points; >7 points are considered elevated. The HADS is a validated questionnaire with good psychometric properties widely used in clinical settings [96]. All participants complete the HADS at baseline and 9 months after randomization.

###### Subjective memory decline

change from baseline to 9 months in the Subjective Memory Decline scale [97]. Four questions assess self-perceived increasing difficulties in everyday memory, yielding a total score from 0 to 8. Higher scores indicate greater perceived memory decline. In addition, there is a question about whether the person has particular concerns regarding self-experienced memory decline. All participants complete this scale at baseline and 9 months after randomization.

###### Additional psychosocial outcomes

change from baseline to 9 months in patient-reported stress, loneliness, social support, and self-esteem. Perceived stress is assessed using the 14-item Perceived Stress Scale (PSS), rated on a five-point response format, with higher scores indicating greater stress [98]. Loneliness is measured with the UCLA Loneliness Scale (4-point Likert items; total scores 10-40), where higher scores reflect greater loneliness [99]. Perceived social support is evaluated using the 12-item Multidimensional Scale of Perceived Social Support (MSPSS), which captures support from family, friends, and a significant other on a 7-point Likert scale, with higher scores indicating greater support [100]. Self-esteem is assessed with the 10-item Rosenberg Self-Esteem Scale, rated on a 4-point Likert scale (total scores 10-40), with higher scores indicating greater self-esteem [101]. All participants complete these questionnaires at baseline and 9 months after randomization.

###### Independence in basic and instrumental activities of daily living

assessed at baseline and 9 months by trained research staff through a brief interview with the participant, using the Barthel Index and the Lawton and Brody Scale [102, 103]. The Barthel Index has 10 items covering basic activities of daily living (feeding, bathing, grooming, dressing, continence, toilet use, transfers, mobility and stairs), with a total score from 0 to 100 points. The Lawton and Brody scale has 8 items covering instrumental activities of daily living (ability to use the phone, shopping, food preparation, housekeeping, laundry, mode of transportation, responsibility for own medication, ability to handle finances). Each item is scored as independent = 1, dependent = 0, with a total score from 0 to 8 points. Higher scores indicate greater independence in basic and instrumental activities of daily living.

###### Clinical adverse events

incidence of clinical events during the study, i.e., during the 9-month intervention and during the 3-month follow-up (12 months after randomization), including worsening HF [104], hospitalization (cardiovascular and non-cardiovascular related), major adverse cardiovascular events and mortality. Upon enrolment, all participants are encouraged to regularly inform study staff of any adverse events that take place during the study period. Regular communication of the research team with the recruiting cardiologists facilitates capturing the study adverse events. Further, at the end of months 3, 9 and 12, participants complete a questionnaire to report any adverse events experienced during the preceding months. If a new event is captured, the cardiologist responsible is contacted to complete a detailed form documenting the event and recommended actions. At the end of month 9, the study clinicians have a clinical evaluation with each participant to ensure relevant adverse events have been captured. This consultation is preferably in person but may be via telephone if an in-person appointment is not feasible.

###### Long-term clinical outcomes

incidence of clinical events 5 and 10 years after the study. Participants may consent for the study staff to access their health records to collect 5- and 10-year data on cardiovascular and non-cardiovascular hospitalizations, major adverse cardiovascular events and mortality. If consented, mortality data will also be obtained by a study researcher through the National Death Registry (*Índice Nacional de Defunciones:* <u>link</u>). Given the timeline of the project, this outcome will be examined using structural resources from the research group.

###### DNA and RNA analysis

including genome-wide analysis, transcriptomics and epigenomics. Genome-wide genotyping will be used to compute outcome-specific polygenic risk scores. DNA extraction and genotyping will be performed at the Genomic Center (GENYO) in Granada using the advanced genotyping array (Illumina - Infinium Global Screening Array-24 v3.0 Kit). To compute the outcome-specific polygenic score (e.g., for PA or inflammation) we will utilize previously derived and validated polygenic scores, and the single nucleotide polymorphism (SNP)-specific weights for computation will be derived from best available GWAS (Genome-wide association studies) at the time of performing the analyses. The polygenic scores are constructed utilizing SBayesR summary statistics methodology. SBayesR methodology is based on multiple regression models and a reference link disequilibrium estimated from the genotype correlation matrix. The polygenic scores will be computed as a sum of risk alleles, as weighted by risk allele effect sizes [105]. In addition, gene expression and epigenetic analyses based on RNA and DNA methylation will be conducted, respectively [106].

The genome-wide genotyping will be performed only at baseline; while transcriptomic and epigenomic analyses will be conducted at baseline and 9 months after randomization, using the participant blood samples stored in the Granada biobank.

Cost-effectiveness: After study completion, we plan to conduct analyses of cost-effectiveness and Social Return on Investment (SROI) using structural resources from the research group.

##### Additional Measures related to the Intervention

<u>Feasibility, usability and acceptability of the intervention</u> is evaluated at 9-month follow-up based on patient perceptions through questionnaires and semi-structured interviews. All participants complete the System Usability Scale [107], which has been adapted to match the STEP-IN intervention. The semi-structured interviews will be performed in a subsample of participants; the sample size will be determined according to the qualitative methodological approach and the adequacy of the data collected. Potential topics may include motivators, barriers and facilitators to be physically active, usability of the Google Fitbit device and STEP-IN online platform, ability to engage in the step-based PA program as intended and intention to continue to incorporate the achieved PA levels into their long-term routine. Further, prior to the coaching sessions at months 3 and 9, participants complete a set of study-specific questions developed by the research team to gather feedback on different components of the intervention via RedCAP®, including the Fitbit device, online platform, step progression goals, WhatsApp messaging and motivational badges.

In addition to this participant-reported measures, several metrics will be considered to determine whether the intervention is feasible. Adherence includes two components: (i) Google Fitbit adherence and (ii) coaching session adherence. Google Fitbit adherence refers to regularly wearing the Google Fitbit device, so that valid data are collected and can be used for individual goal settings and progression. It is calculated using a non-wear algorithm based on heart rate and step count (**see suppl. 4**), implemented within the STEP-IN Wearable Data Management App (https://github.com/PROFITH/stepinWearable). Google Fitbit adherence is defined in two ways: (i) percentage of 14-day windows in which there was enough valid data to calculate the upcoming 14-day goal, and (ii) percentage of valid days compared to the total number of intervention days. Coaching sessions adherence refers to attending the first two coaching sessions scheduled at baseline and at month 3. The coaching session at the end of month 9 is not considered since the session is performed after the month 9 evaluations (thus, after the primary endpoint), with the purpose to encourage PA maintenance after the study. Adherence will be summarized descriptively for feasibility purposes, and incorporated into sensitivity, moderation and exploratory analyses to test its potential influence on intervention efficacy [108]. For descriptive purposes, we may also report the percentage of step goals achieved out of the total number of goals sent to each participant.

Additional feasibility metrics may include descriptive reporting of: (i) significant technical difficulties experienced by participants related to the intervention, (ii) average number of phone calls per participant during the 9-month intervention for encouragement or resolution of technical difficulties, and (iii) intervention discontinuation rate (i.e., proportion of randomized participants who permanently discontinue the intervention).

<u>Participant-perceptions of their PA</u>: to understand how participants perceive the step-based activities they engage in, throughout the 9 months, those in the intervention group receive a link to a REDCap® questionnaire via WhatsApp message to rate their: (i) perceived exertion every 2 weeks using the Borg scale [52] (“Please think about the last two weeks. Rate how much effort the activity took when you were active. Indicate your overall perception of the effort on a scale of 6 to 20”), and (ii) enjoyment once a month through the short version of the Physical Activity Enjoyment Scale (PACES) [109, 110] (“Think about the physical activity you’ve consciously engaged in over the past month and rate the following statements on a scale of 1 to 7, where 1 = strongly disagree and 7 = strongly agree”).

##### Additional information

Several variables are collected to characterize the sample and/or to adjust our analyses, as they may influence the change in some of the measured outcomes.

###### Comorbidities and medical history

Research staff retrieves relevant comorbidities and medical history from participants’ health records at baseline.

###### Estimated mortality risk

The Meta-Analysis Global Group In Chronic HF (MAGGIC) risk score will be used to estimate participant’s mortality risk at baseline. Thirteen variables are entered into an open-access <u>calculator</u>: age, sex, body mass index, systolic blood pressure, ejection fraction, creatinine, current smoker, diabetes mellitus, chronic obstructive pulmonary disease, NYHA class, HF duration ≥18 months, β-blocker use, and angiotensin-converting enzyme inhibitor use.

###### Sociodemographic and gender-related factors

All participants are asked sociodemographic-related questions such as education level, including some questions from the Stanford Gender-Related Variables for Health Research (encompassing gender norms, traits and relations) [111] at baseline.

###### Medication

Research staff retrieves prescribed medications from participants’ health records at baseline and 9-months.

###### Clinical evaluation

Study clinicians classify participants under a NYHA category based on current symptoms at baseline and at 9-months.

## Safety and adverse events

The center where most of the evaluations take place (iMUDS) is located next to the emergency unit (200 meters) and the ambulance unit (600 meters) of a hospital. iMUDS has a fully equipped first aid kit and automatic defibrillator and obtained the Andalusian Certification of “Cardioprotected Center” (Decreto 22/2012 of February 14th). Members of the project team receive training in cardiopulmonary resuscitation and the use of a semi-automatic defibrillator. To maximize the safety of the STEP-IN intervention, the step goals are individualized based on participant’s baseline activity level and progression, and the study staff reviews their step counts and cadence, and ratings of perceived exertion. In the first coaching session, participants in the intervention receive guidance on exercising safely (see https://github.com/STEPIN-PROJECT).

Whenever an adverse event is identified, the study staff have close communication with the clinical team to record the diagnosis according to the Common Terminology Criteria for Adverse Events (CTCAE v6.0) and proposed progression. The number and type of adverse events occurring during the study will be compared between the study arms as explained in the outcomes section.

If a participant experiences a health-related adverse event requiring a medically prescribed temporary restriction on PA, goal setting and progression are paused. Once the participant obtains medical clearance by the treating cardiologist, a new 2-week baseline period is initiated to reassess current step levels, and subsequent goals are set based on this updated baseline. If needed, a tailored progression may be applied (e.g., slower progression than planned) depending on the health status of the participant and the recommendations from the clinical team.

## Statistical analysis

A detailed description of the statistical analysis plan for the STEP-IN trial will be uploaded to Clinicaltrials.gov (NCT07204834).

### Framework and timing

A superiority hypothesis testing framework is used. In the main analysis, we will compare whether providing the step-based PA intervention in addition to usual care is superior to usual care alone. The final analysis will be performed after collecting and processing the data of the primary and secondary outcomes.

### Brief description of the primary and secondary analyses

Intention-to-treat will be used for the main analyses of primary, secondary and tertiary outcomes. All randomized participants will be included in the analysis, based on the groups to which they were initially randomly assigned to. This implies that some participants will have valid data at both time points, while some might have missing data at baseline or post-intervention assessment, what is also known as “available-case intention-to-treat”. Further, multiple imputation methods will be considered in sensitivity analyses to assess the robustness of the findings to missing data [112]. Additional sensitivity analyses considering different levels of adherence will be conducted.

The efficacy of the intervention on primary, secondary and tertiary outcomes will be analyzed using constrained baseline (meaning baseline adjusted) linear mixed models, which account for baseline differences among the study groups. The models will include fixed effects for time (two levels) and treatment (two levels) as well as the participant identifier as a random effect. The main statistical analyses on the primary outcome will be performed by a researcher not involved in the recruitment, evaluations and intervention of the trial, and who will be blinded to treatment allocation by coding the study groups (e.g., A, B).

### Moderation, mediation, and additional secondary analyses

We will conduct prespecified moderation analyses to examine whether intervention effects vary by participant’s age, sex, education level and baseline level of the outcome of interest (dichotomized at the median or based on clinical cut-offs). If the sample distribution permits, we will also test moderation by ejection fraction category (reduced vs. mildly reduced) and NYHA functional class (II vs. III).

As secondary, exploratory analysis, we will test potential mediation pathways. For instance, we may explore whether improvements in functional capacity as assessed by the 6MWT translate into improvements in markers of cardiometabolic health (e.g., blood cholesterol and glucose). We may also explore whether reductions in systemic inflammation, particularly hs-CRP, translate into improvements in clinical, and heart- and brain-health outcomes.

In addition, we will run exploratory analyses to capture the trajectory of changes in 6MWT distance, KCCQ scales, steps metrics and 24-hour movement behaviors over time using the 4 time-points available (baseline and months 3, 9 and 12). Finally, cross-sectional analyses using baseline data and methodological studies such as agreement among different PA monitors may also be conducted by the research team.

### Confidence intervals and p values

All statistical tests will be two-tailed. P for significance will be set at 0.05 and 95% confidence intervals will be estimated. Since only one primary outcome has been defined, the other outcomes do not require adjustment for multiple testing and will therefore be considered secondary and exploratory.

### Statistical interim analysis and stopping guidance

There will be one pre-specified interim analysis to test whether the 9-month intervention is successful at changing the target behavior, i.e., increasing steps and PA metrics. If not successful, the research team may implement modifications to the protocol, such as changes to the eligibility criteria (e.g., exclude participants with high PA levels at baseline) or to the intervention [32]. Any modifications will be registered as protocol deviations in Clinicaltrials.gov. This interim analysis will be conducted by the core research team once 50 participants (25% of the sample) have completed the 9-month follow-up. The change in step and PA metrics from baseline to 9 months will be compared between the intervention and control groups using constrained baseline linear mixed models. The primary outcome and other secondary outcomes will not be analyzed in the interim analysis, as the total sample size is needed to have the power to properly address these research questions. Since only steps and PA metrics are tested in this interim analysis, the results will be shared with the core research team. The Principal Investigator has the ultimate authority to modify the trial based on these results.

The interim analysis will also report frequency and percentage of adverse events by groups. Although the sample size might not be enough to draw robust conclusions, if large differences between groups in life-threatening events or death rates are noted, they will be shared with the Research Ethics Board who will make the decision to continue, stop or modify the trial concerning safety issues.

### Data management and sharing, and dissemination

The STEP-IN trial uses two data storage systems: (i) the REDCap® platform, an online software for the management of research databases, is used for the storage and management of all non-imaging information; (ii) the STEP-IN server is used to store scanned copies of participants pseudonymized data collected on paper-based forms, as well as the brain MRI data. Any physical copies of data collection forms are securely stored in a locked cabinet at the iMUDS facility. Upon enrolment in the trial, participants are assigned a unique code. Thus, data are pseudonymized. Information linking the code to the identifiable information is kept separately in a password-protected file, to ensure non-attribution to an identified or identifiable individual. The PI will have access to the final dataset and will provide reasonable and responsible access to the pseudonymized data to other researchers. All data undergoes thorough quality control checks such as visual inspection of imaging data, double correction of paper-pencil cognitive tests, and verification of data integrity in REDCap® by different study staff. Moreover, the project manager monitors trial conduct centrally across the three participating hospitals. Monitoring includes ongoing review of recruitment, completion of scheduled assessments, and completeness of trial records in REDCap®. The study will adhere to the FAIR principles (Findability, Accessibility, Interoperability, and Reusability), and meta-data, including descriptions of the study design, data collection procedures and variables collected, will be made publicly available (https://github.com/STEPIN-PROJECT).

A DOI (Digital Object Identifier) will be issued to every published record. Study results will be disseminated through peer-reviewed journals, national and international conferences and shared via social media and press releases with patients, caregivers, physicians, exercise professionals and the broader medical and scientific community. When applicable (e.g., local events with the target population), plan language will be used for dissemination.

Data files, including individual participant data (IPD) and data dictionaries, will be available under restricted access upon reasonable request to Prof. FB Ortega, approximately 12 months after the primary outcome paper is published. Data requests must include the research aim, hypothesis, data required and a data analysis plan. A data access committee will be created to revise the data requests. A data monitoring committee does not exist in the funding system in Spain.

## Discussion

Engaging in regular PA is a well-established clinical recommendation for people with HF [2], yet many of these patients are not physically active [19]. With the advent of wearable technology, step-based PA programs have emerged as an alternative approach to prescribing and monitoring PA remotely. Prospective cohorts have shown an inverse dose-response association between daily step counts and cadence, and the incidence of major chronic diseases and mortality [113–115]. Notably, benefits are greatest amongst the least active individuals, supporting step-based interventions as a promising strategy for low-active populations. Building on this, we have co-developed the STEP-IN trial tailored to individuals with HFrEEF, who due to the specific-disease symptomatology and co-morbidities, often have low PA levels. We hypothesize that adding a 9-month, individualized, digitally supported, remotely monitored, goal-oriented step-based PA intervention to the usual care will lead to greater improvements in functional capacity, patient-perceived symptoms and limitations, blood-based inflammatory markers, step metrics and 24-hour movement behaviors when compared to usual care alone in individuals with HFrEF.

Functional capacity is a key indicator of clinical status in patients with HFrEF [16, 39–41]. Expert organizations recommend the use of the 6MWT as a simple, safe, and valid tool to estimate functional capacity and predict clinical outcomes in this population [2, 7]. Exercise programs including aerobic and resistance training sessions of moderate to vigorous intensity lasting 15- to 100-minutes, 2 to 7 days per week for 3 to 26 weeks have shown improvements in 6MWT distance ranging from 20 to 85 meters in people with HF [8–11]. However, step count prescription alone may fail to ensure sufficient time spent at moderate intensity, which could limit improvements in functional capacity [30]. In response, the STEP-IN PA intervention leverages wearable devices to increase both step counts and step cadence.

Given the systemic effects of being physically active [116], we expect both global and organ-specific mechanisms to contribute to the health benefits of the STEP-IN intervention, with a reduction in systemic inflammation representing a key pathway [66, 67, 117]. For instance, at a global level, the STEP-IN intervention may improve patient-reported symptoms and prognosis, as walking intensity has been inversely associated with HF symptoms and progression of the disease [118, 119]. The biweekly progression in step prescription may support gradual, sustainable changes in daily habits, which may facilitate long-term PA maintenance beyond what is typically achieved with short-term, in-person interventions [24, 47]. The step-based PA program may also improve cardiometabolic and psychosocial health (e.g., better control of blood lipids and glucose, reduced depression symptoms, improved QoL) [22, 120, 121]. Reaching anti-inflammatory effects would be clinically relevant as, for instance, elevated concentrations of hs-CRP are linked to higher symptom burden and adverse prognosis in HF [122]. At an organ-specific level, the anti-inflammatory effects of exercise may help preserve the heart-brain signaling – which is often disrupted in this population [123–125] – by improving cardiovascular (e.g., left ventricular ejection fraction [126]) and cerebrovascular function and cognition (e.g., cerebral blood flow, executive function [127]).

Beyond the clinical and behavioural components, the operationalization of wearable-supported interventions underscores critical technical and methodological challenges. While commercial wearable devices offer practical solutions for continuous remote monitoring, relying on proprietary, closed-source software ecosystems presents substantial barriers to full data ownership and computational reproducibility. Proprietary algorithms often function as “black boxes”, where updates or parameter changes can unpredictably alter feature extraction (e.g., step or heart rate estimation) across study waves or even within the same study participants. To overcome these constraints, research must transition toward open-source analytical software and data management frameworks, such as the R/Shiny application developed for STEP-IN, which allows researchers to maintain complete auditability of clinical decision rules, ensure transparent data pipelines, and guarantee that intervention protocols can be replicated or adapted by independent research teams across diverse clinical settings.

## Strengths and limitations

Several limitations should be acknowledged in this trial. Due to the behavioral nature of the intervention, blinding of participants is not possible and can introduce performance or expectation bias. However, staff in charge of the follow-up evaluations are blinded to participants’ group assignment. Adherence to device wear, data synchronization and engagement with the step goals may vary across participants, potentially influencing the intervention dose received. Detection of steps and estimation of heart rate are performed with proprietary algorithms by Google Fitbit, which might compromise the stability, transparency, and reproducibility of these measures.

This trial also has several strengths. STEP-IN proposes a novel wearable-supported, step-based PA intervention in adults with HF, a population in which feasible, scalable strategies to promote daily movement are urgently needed. Remote monitoring reduces the burden of in-person visits typically required in traditional center-based PA programs, thereby improving accessibility for people living in both urban and rural areas, whilst facilitating its future implementation in clinical practice. Further, the intervention considers both participant perceptions and device-measured PA to individualize the goal setting throughout the 9 months, adapting the program to each participant’s progression. The involvement of caregivers when needed is also considered a strength, as it reflects the reality of many individuals with HFrEF. Notably, integrating outcomes of objective measures, patient perceptions, biological mechanisms and behaviors strengthens the clinical and translational relevance of the STEP IN trial. Such a comprehensive design will enable moderation and mediation analyses to understand not only whether the intervention works, but also for whom and through which mechanisms. From an infrastructure perspective, a major strength is the development of the STEP-IN Wearable Data Management App as a fully open-source research software (GPL-3.0 license). Providing an open codebase grants research teams full control over data processing pipelines and decision-making logic, maximizing transparency and reproducibility, and promoting collaboration. Finally, we have incorporated a 12-month follow-up to understand the sustainable effects of the program on key primary and secondary outcomes.

## Declarations

### Ethics approval and consent to participate

The STEP-IN trial has been approved by the Provincial Ethics Committee of Granada (*Comité Ético de Investigación CEI/CEIM*) in Spain (reference number: SICEIA-2025-001172, approval date: 4^th^ July 2025). All eligible participants interested in the trial provide written informed consent before enrollment.

### Consent for publication

Not applicable

### Availability of data and materials

Data sharing is not applicable as no datasets were generated or analyzed during the current study protocol. The full trial protocol, statistical analysis plan, statistical code and supporting study materials (e.g., standard operating procedures) will be made publicly available in the following open access repository to facilitate replication: https://github.com/STEPIN-PROJECT.

### Authors’ contributions

FBO conceived the study, secured funding, and supervises the project with SVA. SVA contributed to the study design and participant assessments and led the manuscript writing. AIMS contributed to baseline participant assessments, the delivery of the PA intervention and led the manuscript writing of several sections. EJBM contributed to the study design, participant assessments and manuscript drafting. JGSR, SLF and FMRS contributed to study conception and are responsible for participant recruitment and clinical monitoring. JHM contributed to software development and the technical infrastructure supporting intervention delivery and monitoring. JSM, LSA, LTQ, JFO, BFG, ACP, MTRP, MOR, AT, IMF and SMG contributed to participant assessments. JPMB contributed to clinical screening for eligibility for brain MRI assessments. PSU, TMHE, EAB, SHK, IPS, AC, IEC, RGO and EME contributed to study conception and design. All authors critically revised the manuscript and approved the final version for publication.

## Data Availability

Data sharing is not applicable as no datasets were generated or analyzed during the current study protocol. Supporting study materials (e.g., standard operating procedures) will be made publicly available in an open access repository to facilitate replication.

https://github.com/STEPIN-PROJECT

https://github.com/PROFITH/stepinWearable

## Acknowledgments

We thank Dr. María Rodriguez-Ayllon for performing the randomization of the study participants as an external researcher to the project. We thank Dr. José Rafael Mora González for assisting with the creation of the motivational components of the PA intervention. We thank Veronica Cabanas Sanchez and Vicente Martinez-Vizcaino for assisting with the sample size calculation, and to Marcos Rodríguez Fernández, from Maxima Consultoria, the biostatistician company that provided the final guidance and verification of sample and power calculations. This work is part of a PhD thesis conducted within the framework of the Doctoral Program in Biomedicine at the University of Granada, Granada, Spain.

## List of abbreviations

**Abbreviation Definition**

2D: Two-dimensional
3D: Three-dimensional
6MWT: Six-minute walk test
API: Application programming interface
BBB: Blood–brain barrier
CI: Confidence interval
CIMCYC: Mind, Brain and Behavior Research Centre
CONSORT: Consolidated Standards of Reporting Trials
CTCAE: Common Terminology Criteria for Adverse Events
DCCS: Dimensional Change Card Sort
DNA: Deoxyribonucleic acid
DOI: Digital object identifier
DSST: Digit Symbol Substitution Test
EDTA: Ethylenediaminetetraacetic acid
FAIR: Findability, Accessibility, Interoperability, and Reusability
GENYO: Pfizer–University of Granada–Junta de Andalucía Centre for Genomics and Oncology Research
GPL-3.0: GNU General Public License, version 3.0
GWAS: Genome-wide association studies
HADS: Hospital Anxiety and Depression Scale
HF: Heart failure
HFpEF: Heart failure with preserved ejection fraction
HFrEF: Heart failure with reduced ejection fraction
hs-CRP: High-sensitivity C-reactive protein
ICC: Intraclass correlation coefficient
IL-1β: Interleukin-1 beta
IL-6: Interleukin-6
IL-10: Interleukin-10
IL-RA: Interleukin-1 receptor antagonist
iMUDS: Sport and Health University Research Institute
IPD: Individual participant data
KCCQ: Kansas City Cardiomyopathy Questionnaire
KCCQ-CSS: Kansas City Cardiomyopathy Questionnaire–Clinical Summary Score
LVEF: Left ventricular ejection fraction
MAGGIC: Meta-Analysis Global Group in Chronic Heart Failure
MoCA: Montreal Cognitive Assessment
MRI: Magnetic resonance imaging
MSPSS: Multidimensional Scale of Perceived Social Support
NIH: National Institutes of Health
NT-proBNP: N-terminal pro-B-type natriuretic peptide
NYHA: New York Heart Association
PA: Physical activity
PACES: Physical Activity Enjoyment Scale
PI: Principal investigator
PPI: Patient and public involvement
PSMT: Picture Sequence Memory Test
PSS: Perceived Stress Scale
QoL: Quality of life
RCT: Randomized controlled trial
REDCap: Research Electronic Data Capture
RNA: Ribonucleic acid
SAGER: Sex and Gender Equity in Research
SNP: Single nucleotide polymorphism
SPIRIT: Standard Protocol Items: Recommendations for Interventional Trials
SROI: Social return on investment
TIDieR: Template for Intervention Description and Replication
TMT-A: Trail Making Test Part A
TMT-B: Trail Making Test Part B
TNF-α: Tumor necrosis factor-alpha
UCLA: University of California, Los Angeles
V̇O₂peak: Peak oxygen uptake
WHO: World Health Organization

## References

1. Timmis A, Petersen SE, Van Belle E, Townsend N, Conrad N, Kaplon-Cieslicka A, et al. European Society of Cardiology: cardiovascular disease statistics 2025. Eur Heart J. 2026;47:3499–543. 10.1093/eurheartj/ehag345.

2. Køber L, Adamo M, Ruwald A-C, Tomasoni D, Anderson LJ, Andersson C, et al. 2026 ESC Guidelines for the management of heart failure: Developed by the task force for the management of heart failure of the European Society of Cardiology (ESC)With the special contribution of the Heart Failure Association (HFA) of the ESCEndorsed by the European Association for Cardio-Thoracic Surgery (EACTS). Eur Heart J. 2026;:ehag100. 10.1093/eurheartj/ehag100.

3. Khan MS, Samman Tahhan A, Vaduganathan M, Greene SJ, Alrohaibani A, Anker SD, et al. Trends in prevalence of comorbidities in heart failure clinical trials. European Journal of Heart Failure. 2020;22:1032–42. 10.1002/ejhf.1818.

4. Wolters FJ, Segufa RA, Darweesh SKL, Bos D, Ikram MA, Sabayan B, et al. Coronary heart disease, heart failure, and the risk of dementia: A systematic review and meta-analysis. Alzheimer’s & Dementia. 2018;14:1493–504. 10.1016/j.jalz.2018.01.007.

5. Bragazzi NL, Zhong W, Shu J, Abu Much A, Lotan D, Grupper A, et al. Burden of heart failure and underlying causes in 195 countries and territories from 1990 to 2017. European Journal of Preventive Cardiology. 2021;28:1682–90. 10.1093/eurjpc/zwaa147.

6. Comín-Colet J, Anguita M, Formiga F, Almenar L, Crespo-Leiro MG, Manzano L, et al. Health-related Quality of Life of Patients With Chronic Systolic Heart Failure in Spain: Results of the VIDA-IC Study. Rev Esp Cardiol (Engl Ed). 2016;69:256–71. 10.1016/j.rec.2015.07.030.

7. Bäck M, Wilhelm M, Marcin T, Machado FVC, Sandberg A, Buccheri S, et al. 2026 ESC Guidelines on cardiac rehabilitation: Developed by the task force on cardiac rehabilitation of the European Society of Cardiology (ESC)Endorsed by the European Society of Physical and Rehabilitation Medicine (ESPRM) and World Organization of Family Doctors (WONCA). Eur Heart J. 2026;:ehag099. 10.1093/eurheartj/ehag099.

8. Taylor RS, Walker S, Ciani O, Warren F, Smart NA, Piepoli M, et al. Exercise-based cardiac rehabilitation for chronic heart failure: the EXTRAMATCH II individual participant data meta-analysis. Health Technol Assess. 2019;23:1–98. 10.3310/hta23250.

9. Akhtar KH, Johnston S, Zhao YD, Amil F, Ford L, Lindenfeld J, et al. Meta-analysis Analyzing the Effect of Therapies on 6-Minute Walk Distance in Heart Failure With Reduced Ejection Fraction. American Journal of Cardiology. 2022;178:72–9. 10.1016/j.amjcard.2022.05.023.

10. Tol BAF van, Huijsmans RJ, Kroon DW, Schothorst M, Kwakkel G. Effects of exercise training on cardiac performance, exercise capacity and quality of life in patients with heart failure: A meta-analysis. European Journal of Heart Failure. 2006;8:841–50. 10.1016/j.ejheart.2006.02.013.

11. Tegegne TK, Rawstorn JC, Nourse RA, Kibret KT, Ahmed KY, Maddison R. Effects of exercise-based cardiac rehabilitation delivery modes on exercise capacity and health-related quality of life in heart failure: a systematic review and network meta-analysis. Open Heart. 2022;9. 10.1136/openhrt-2021-001949.

12. Flynn KE, Piña IL, Whellan DJ, Lin L, Blumenthal JA, Ellis SJ, et al. Effects of Exercise Training on Health Status in Patients With Chronic Heart Failure: HF-ACTION Randomized Controlled Trial. JAMA. 2009;301:1451–9. 10.1001/jama.2009.457.

13. Mueller S, Winzer EB, Duvinage A, Gevaert AB, Edelmann F, Haller B, et al. Effect of High-Intensity Interval Training, Moderate Continuous Training, or Guideline-Based Physical Activity Advice on Peak Oxygen Consumption in Patients With Heart Failure With Preserved Ejection Fraction: A Randomized Clinical Trial. JAMA. 2021;325:542–51. 10.1001/jama.2020.26812.

14. Vetrovsky T, Siranec M, Frybova T, Gant I, Svobodova I, Linhart A, et al. Lifestyle Walking Intervention for Patients With Heart Failure With Reduced Ejection Fraction: The WATCHFUL Trial. Circulation. 2024;149:177–88. 10.1161/CIRCULATIONAHA.123.067395.

15. Djouhri M, Latreche S, Benkheda S, Chibane A. Impact of therapeutic optimization and prevalence of reverse remodeling in heart failure with reduced ejection fraction. About a series of 252 patients. Archives of Cardiovascular Diseases Supplements. 2023;15:43. 10.1016/j.acvdsp.2022.10.077.

16. Taylor RS, Long L, Mordi IR, Madsen MT, Davies EJ, Dalal H, et al. Exercise-Based Rehabilitation for Heart Failure: Cochrane Systematic Review, Meta-Analysis, and Trial Sequential Analysis. JACC: Heart Failure. 2019;7:691–705. 10.1016/j.jchf.2019.04.023.

17. Myhre PL, Kleiven Ø, Berge K, Grundtvig M, Gullestad L, Ørn S. Changes in 6-min walk test is an independent predictor of death in chronic heart failure with reduced ejection fraction. European Journal of Heart Failure. 2024;26:2608–15. 10.1002/ejhf.3391.

18. Scrutinio D, Guida P, Rovere MTL, Bussotti M, Corrà U, Forni G, et al. Functional outcome after cardiac rehabilitation and its association with survival in heart failure across the spectrum of ejection fraction. European Journal of Internal Medicine. 2023;110:86–92. 10.1016/j.ejim.2023.02.002.

19. Jordan C, Charman SJ, Batterham AM, Flynn D, Houghton D, Errington L, et al. Habitual physical activity levels of adults with heart failure: systematic review and meta-analysis. Heart. 2023;109:1357–62. 10.1136/heartjnl-2022-321943.

20. O’Connor CM, Whellan DJ, Lee KL, Keteyian SJ, Cooper LS, Ellis SJ, et al. Efficacy and Safety of Exercise Training in Patients With Chronic Heart Failure: HF-ACTION Randomized Controlled Trial. JAMA. 2009;301:1439–50. 10.1001/jama.2009.454.

21. Dibben GO, Hillsdon M, Dalal HM, Tang LH, Doherty PJ, Taylor R. Home-based cardiac rehabilitation and physical activity in people with heart failure: a secondary analysis of the REACH-HF randomised controlled trials. BMJ Open. 2023;13:e063284. 10.1136/bmjopen-2022-063284.

22. Molloy C, Long L, Mordi IR, Bridges C, Sagar VA, Davies EJ, et al. Exercise-based cardiac rehabilitation for adults with heart failure. Cochrane Database Syst Rev. 2024;3:CD003331. 10.1002/14651858.CD003331.pub6.

23. Bozkurt B, Fonarow GC, Goldberg LR, Guglin M, Josephson RA, Forman DE, et al. Cardiac Rehabilitation for Patients With Heart Failure: JACC Expert Panel. Journal of the American College of Cardiology. 2021;77:1454–69. 10.1016/j.jacc.2021.01.030.

24. Amirova A, Fteropoulli T, Williams P, Haddad M. Efficacy of interventions to increase physical activity for people with heart failure: a meta-analysis. Open Heart. 2021;8:e001687. 10.1136/openhrt-2021-001687.

25. Amirova A, Lucas R, Cowie MR, Haddad M. Perceived barriers and enablers influencing physical activity in heart failure: A qualitative one-to-one interview study. PLOS ONE. 2022;17:e0271743. 10.1371/journal.pone.0271743.

26. Höchsmann C, Knaier R, Eymann J, Hintermann J, Infanger D, Schmidt-Trucksäss A. Validity of activity trackers, smartphones, and phone applications to measure steps in various walking conditions. Scandinavian Journal of Medicine & Science in Sports. 2018;28:1818–27. 10.1111/sms.13074.

27. Kraus WE, Janz KF, Powell KE, Campbell WW, Jakicic JM, Troiano RP, et al. Daily Step Counts for Measuring Physical Activity Exposure and Its Relation to Health. Medicine & Science in Sports & Exercise. 2019;51:1206. 10.1249/MSS.0000000000001932.

28. Fabien S, Waechter S, Kayode GA, Müller B, Roth M, Koehler F. Smartwatches in the assessment of heart failure patients in epidemiology and pathophysiology studies: A scoping review. ESC Heart Fail. 2025;12:1727–38. 10.1002/ehf2.15226.

29. Henriksen A, Mikalsen MH, Woldaregay AZ, Muzny M, Hartvigsen G, Hopstock LA, et al. Using Fitness Trackers and Smartwatches to Measure Physical Activity in Research: Analysis of Consumer Wrist-Worn Wearables. Journal of Medical Internet Research. 2018;20:e9157. 10.2196/jmir.9157.

30. Whellan DJ. Physical Activity for Patients With Heart Failure With Reduced Ejection Fraction: Pump up the Volume. Circulation. 2024;149:189–91. 10.1161/CIRCULATIONAHA.123.067588.

31. Chan A-W, Boutron I, Hopewell S, Moher D, Schulz KF, Collins GS, et al. SPIRIT 2025 statement: updated guideline for protocols of randomised trials. BMJ. 2025;389:e081477. 10.1136/bmj-2024-081477.

32. Hróbjartsson A, Boutron I, Hopewell S, Moher D, Schulz KF, Collins GS, et al. SPIRIT 2025 explanation and elaboration: updated guideline for protocols of randomised trials. BMJ. 2025;389:e081660. 10.1136/bmj-2024-081660.

33. Hoffmann TC, Glasziou PP, Boutron I, Milne R, Perera R, Moher D, et al. Better reporting of interventions: template for intervention description and replication (TIDieR) checklist and guide. BMJ. 2014;348 mar07 3:g1687–g1687. 10.1136/bmj.g1687.

34. Slade SC, Dionne CE, Underwood M, Buchbinder R. Consensus on Exercise Reporting Template (CERT): Explanation and Elaboration Statement. Br J Sports Med. 2016;50:1428–37. 10.1136/bjsports-2016-096651.

35. Filbey L, Zhu JW, D’Angelo F, Thabane L, Khan MS, Lewis E, et al. Improving representativeness in trials: a call to action from the Global Cardiovascular Clinical Trialists Forum. European Heart Journal. 2023;44:921–30. 10.1093/eurheartj/ehac810.

36. Brueton VC, Tierney J, Stenning S, Harding S, Meredith S, Nazareth I, et al. Strategies to improve retention in randomised trials. Cochrane Database Syst Rev. 2013;:1–126. 10.1002/14651858.MR000032.pub2.

37. Kroesen SH, van Bakel BMA, de Bruin M, Günal A, Scheepmaker A, Aengevaeren WRM, et al. A cardiac-rehab behaviour intervention to reduce sedentary time in coronary artery disease patients: the SIT LESS randomized controlled trial. International Journal of Behavioral Nutrition and Physical Activity. 2024;21:90. 10.1186/s12966-024-01642-2.

38. Lu K, Mehrotra DV, Liu G. Sample size determination for constrained longitudinal data analysis. Statistics in Medicine. 2009;28:679–99. 10.1002/sim.3507.

39. Shoemaker MJ, Curtis AB, Vangsnes E, Dickinson MG. Triangulating Clinically Meaningful Change in the Six-minute Walk Test in Individuals with Chronic Heart Failure: A Systematic Review. Cardiopulmonary Physical Therapy Journal. 2012;23:5.

40. Täger T, Hanholz W, Cebola R, Fröhlich H, Franke J, Doesch A, et al. Minimal important difference for 6-minute walk test distances among patients with chronic heart failure. International Journal of Cardiology. 2014;176:94–8. 10.1016/j.ijcard.2014.06.035.

41. Yehya A, Hahn R, Borlaug B, Delgado V, Ambrosy A, Arena R, et al. Defining Clinically Meaningful Within-Patient Changes in Heart Failure. JACC: Heart Failure. 2026;14:103310. 10.1016/j.jchf.2026.103310.

42. Harris PA, Taylor R, Minor BL, Elliott V, Fernandez M, O’Neal L, et al. The REDCap consortium: Building an international community of software platform partners. Journal of Biomedical Informatics. 2019;95:103208. 10.1016/j.jbi.2019.103208.

43. Schulz KF, Altman DG, Moher D, the CONSORT Group. CONSORT 2010 Statement: updated guidelines for reporting parallel group randomised trials. BMC Medicine. 2010;8:18. 10.1186/1741-7015-8-18.

44. Heidari S, Babor TF, De Castro P, Tort S, Curno M. Sex and Gender Equity in Research: rationale for the SAGER guidelines and recommended use. Research Integrity and Peer Review. 2016;1:2. 10.1186/s41073-016-0007-6.

45. Sicras-Mainar A, Sicras-Navarro A, Palacios B, Varela L, Delgado JF. Epidemiology and treatment of heart failure in Spain: the HF-PATHWAYS study. Revista Española de Cardiología (English Edition). 2022;75:31–8. 10.1016/j.rec.2020.09.033.

46. Michie S, Richardson M, Johnston M, Abraham C, Francis J, Hardeman W, et al. The Behavior Change Technique Taxonomy (v1) of 93 Hierarchically Clustered Techniques: Building an International Consensus for the Reporting of Behavior Change Interventions. Annals of Behavioral Medicine. 2013;46:81–95. 10.1007/s12160-013-9486-6.

47. Gallegos-Rejas VM, Rawstorn JC, Gallagher R, Mahoney R, Thomas EE. Key features in telehealth-delivered cardiac rehabilitation required to optimize cardiovascular health in coronary heart disease: a systematic review and realist synthesis. European Heart Journal - Digital Health. 2024;5:208–18. 10.1093/ehjdh/ztad080.

48. Kenny E, Coyne R, McEvoy JW, McSharry J, Taylor RS, Byrne M. Behaviour change techniques and intervention characteristics in digital cardiac rehabilitation: a systematic review and meta-analysis of randomised controlled trials. Health Psychology Review. 2024;18:189–228. 10.1080/17437199.2023.2185653.

49. Caggianelli G, Iovino P, Rebora P, Occhino G, Zeffiro V, Locatelli G, et al. A Motivational Interviewing Intervention Improves Physical Symptoms in Patients with Heart Failure: A Secondary Outcome Analysis of the Motivate-HF Randomized Controlled Trial. Journal of Pain and Symptom Management. 2022;63:221–229.e1. 10.1016/j.jpainsymman.2021.09.006.

50. Duncan L, Essery R, Dawson S, Ismail Y, Baird J, Butcher K, et al. What are the experiences of people with heart failure regarding participation in physical activity? A systematic review, meta-aggregation and development of a logic model. BMJ Open. 2025;15:e092457. 10.1136/bmjopen-2024-092457.

51. Ringeval M, Wagner G, Denford J, Paré G, Kitsiou S. Fitbit-Based Interventions for Healthy Lifestyle Outcomes: Systematic Review and Meta-Analysis. Journal of Medical Internet Research. 2020;22:e23954. 10.2196/23954.

52. Borg GA. Psychophysical bases of perceived exertion. Med sci sports exerc. 1982;14:377–81.

53. Hilden P, Schwartz JE, Pascual C, Diaz KM, Goldsmith J. How many days are needed? Measurement reliability of wearable device data to assess physical activity. PLOS ONE. 2023;18:e0282162. 10.1371/journal.pone.0282162.

54. Singh B, Murphy A, Maher C, Smith AE. Time to Form a Habit: A Systematic Review and Meta-Analysis of Health Behaviour Habit Formation and Its Determinants. Healthcare. 2024;12:2488. 10.3390/healthcare12232488.

55. Gardner B, Arden MA, Brown D, Eves FF, Green J, Hamilton K, et al. Developing habit-based health behaviour change interventions: twenty-one questions to guide future research. Psychology & Health. 2023;38:518–40. 10.1080/08870446.2021.2003362.

56. Tudor-Locke C, Han H, Aguiar EJ, Barreira TV, Jr JMS, Kang M, et al. How fast is fast enough? Walking cadence (steps/min) as a practical estimate of intensity in adults: a narrative review. Br J Sports Med. 2018;52:776–88. 10.1136/bjsports-2017-097628.

57. Tudor-Locke C, Mora-Gonzalez J, Ducharme SW, Aguiar EJ, Schuna JM, Barreira TV, et al. Walking cadence (steps/min) and intensity in 61–85-year-old adults: the CADENCE-Adults study. Int J Behav Nutr Phys Act. 2021;18:129. 10.1186/s12966-021-01199-4.

58. Corrà U, Giordano A, Marcassa C, Gambarin FI, Gnemmi M, Pistono M. Prognostic value of 6-min walk test compared to cardiopulmonary exercise test in patients with severe heart failure. Journal of Cardiovascular Medicine. 2022;23:379. 10.2459/JCM.0000000000001322.

59. Uszko-Lencer NHMK, Mesquita R, Janssen E, Werter C, Rocca H-PB-L, Pitta F, et al. Reliability, construct validity and determinants of 6-minute walk test performance in patients with chronic heart failure. International Journal of Cardiology. 2017;240:285–90. 10.1016/j.ijcard.2017.02.109.

60. Bellet RN, Adams L, Morris NR. The 6-minute walk test in outpatient cardiac rehabilitation: validity, reliability and responsiveness—a systematic review. Physiotherapy. 2012;98:277–86. 10.1016/j.physio.2011.11.003.

61. ATS Statement. Am J Respir Crit Care Med. 2002;166:111–7. 10.1164/ajrccm.166.1.at1102.

62. Green CP, Porter CB, Bresnahan DR, Spertus JA. Development and evaluation of the Kansas City Cardiomyopathy Questionnaire: a new health status measure for heart failure. Journal of the American College of Cardiology. 2000;35:1245–55. 10.1016/S0735-1097(00)00531-3.

63. Kosiborod M, Soto GE, Jones PG, Krumholz HM, Weintraub WS, Deedwania P, et al. Identifying Heart Failure Patients at High Risk for Near-Term Cardiovascular Events With Serial Health Status Assessments. Circulation. 2007;115:1975–81. 10.1161/CIRCULATIONAHA.106.670901.

64. Comín-Colet J, Garin O, Lupón J, Manito N, Crespo-Leiro MG, Gómez-Bueno M, et al. Validation of the Spanish version of the Kansas city cardiomyopathy questionnaire. Rev Esp Cardiol. 2011;64:51–8. 10.1016/j.recesp.2010.10.003.

65. Spertus JA, Jones PG, Sandhu AT, Arnold SV. Interpreting the Kansas City Cardiomyopathy Questionnaire in Clinical Trials and Clinical Care: JACC State-of-the-Art Review. J Am Coll Cardiol. 2020;76:2379–90. 10.1016/j.jacc.2020.09.542.

66. Fedewa MV, Hathaway ED, Ward-Ritacco CL. Effect of exercise training on C reactive protein: a systematic review and meta-analysis of randomised and non-randomised controlled trials. Br J Sports Med. 2017;51:670–6. 10.1136/bjsports-2016-095999.

67. Milani RV, Lavie CJ, Mehra MR. Reduction in C-reactive protein through cardiac rehabilitation and exercise training. Journal of the American College of Cardiology. 2004;43:1056–61. 10.1016/j.jacc.2003.10.041.

68. Pedersen BK. Physical activity and muscle–brain crosstalk. Nature Reviews Endocrinology. 2019;15:383–92. 10.1038/s41574-019-0174-x.

69. Gleeson M, Bishop NC, Stensel DJ, Lindley MR, Mastana SS, Nimmo MA. The anti-inflammatory effects of exercise: mechanisms and implications for the prevention and treatment of disease. Nature Reviews Immunology. 2011;11:607–15. 10.1038/nri3041.

70. Fridolfsson J, Raustorp A, Börjesson M, Ekblom-Bak E, Ekblom Ö, Arvidsson D. Simple step counting captures comparable health information to complex accelerometer measurements. Journal of Internal Medicine. 2025;297:492–504. 10.1111/joim.20081.

71. Jehn M, Schmidt-Trucksäess A, Schuster T, Hanssen H, Weis M, Halle M, et al. Accelerometer-Based Quantification of 6-Minute Walk Test Performance in Patients With Chronic Heart Failure: Applicability in Telemedicine. Journal of Cardiac Failure. 2009;15:334–40. 10.1016/j.cardfail.2008.11.011.

72. Bergman RJ, Bassett DR, Klein DA. Validity of 2 Devices for Measuring Steps Taken by Older Adults in Assisted-Living Facilities. 2008. 10.1123/jpah.5.s1.s166.

73. Abdul Jabbar K, Mc Ardle R, Lord S, Kerse N, Del Din S, Teh R. Physical Activity in Community-Dwelling Older Adults: Which Real-World Accelerometry Measures Are Robust? A Systematic Review. Sensors. 2023;23:7615. 10.3390/s23177615.

74. Hergenroeder AL, Barone Gibbs B, Kotlarczyk MP, Kowalsky RJ, Perera S, Brach JS. Accuracy of Objective Physical Activity Monitors in Measuring Steps in Older Adults. Gerontology and Geriatric Medicine. 2018;4:2333721418781126. 10.1177/2333721418781126.

75. Jehn M, Prescher S, Koehler K, Haehling S von, Winkler S, Deckwart O, et al. Tele-accelerometry as a novel technique for assessing functional status in patients with heart failure: Feasibility, reliability and patient safety. International Journal of Cardiology. 2013;168:4723–8. 10.1016/j.ijcard.2013.07.171.

76. Zhao Y, Hu Y, Smith JP, Strauss J, Yang G. Cohort Profile: The China Health and Retirement Longitudinal Study (CHARLS). Int J Epidemiol. 2014;43:61–8. 10.1093/ije/dys203.

77. Castellanos A, López AM, Salinas MÁ, Álvarez JC, Álvarez D, García G, et al. Impact of Gyroscope Integration, Sensor Placement, and Activity Granularity on Human Activity Recognition Performance. Sensors. 2026;26:3683. 10.3390/s26123683.

78. Rodríguez-Artalejo F, Pérez-Gómez B, Rodríguez-Artalejo F, Pérez-Gómez B. Precision medicine and public health research in primary care: the IMPaCT cohort. Revista Clínica de Medicina de Familia. 2024;17:213–5. 10.55783/rcmf.170401.

79. Schumann M, Feuerbacher JF, Heinrich L, Olvera-Rojas M, Sclafani A, Brønd JC, et al. Using Free-Living Heart Rate Data as an Objective Method to Assess Physical Activity: A Scoping Review and Recommendations by the INTERLIVE-Network Targeting Consumer Wearables. Sports Med. 2025;55:275–300. 10.1007/s40279-024-02159-1.

80. Nasreddine ZS, Phillips NA, Bédirian V, Charbonneau S, Whitehead V, Collin I, et al. The Montreal Cognitive Assessment, MoCA: a brief screening tool for mild cognitive impairment. J Am Geriatr Soc. 2005;53:695–9. 10.1111/j.1532-5415.2005.53221.x.

81. Reitan RM. Validity of the Trail Making Test as an Indicator of Organic Brain Damage. Percept Mot Skills. 1958;8:271–6. 10.2466/pms.1958.8.3.271.

82. Jaeger J. Digit Symbol Substitution Test: The Case for Sensitivity Over Specificity in Neuropsychological Testing. J Clin Psychopharmacol. 2018;38:513–9. 10.1097/JCP.0000000000000941.

83. Zelazo PD, Anderson JE, Richler J, Wallner-Allen K, Beaumont JL, Weintraub S. II. NIH Toolbox Cognition Battery (CB): measuring executive function and attention. Monogr Soc Res Child Dev. 2013;78:16–33. 10.1111/mono.12032.

84. Toval A, Solis-Urra P, Bakker EA, Sánchez-Aranda L, Fernández-Ortega J, Prieto C, et al. Exercise and brain health in patients with coronary artery disease: study protocol for the HEART-BRAIN randomized controlled trial. Front Aging Neurosci. 2024;16. 10.3389/fnagi.2024.1437567.

85. Martín-Fuentes I, Fernandez-Gamez B, Vidal-Almela S, Caro-Rus A, Solis-Urra P, Sánchez-Aranda L, et al. Understanding Cerebral Blood Flow Dynamics for Alzheimer’s Disease Prevention Through Acute Exercise (flADex): Protocol for a Randomized Crossover Trial. Brain and Behavior. 2025;15:e70636. 10.1002/brb3.70636.

86. Cruz-Jentoft AJ, Bahat G, Bauer J, Boirie Y, Bruyère O, Cederholm T, et al. Sarcopenia: revised European consensus on definition and diagnosis. Age Ageing. 2019;48:16–31. 10.1093/ageing/afy169.

87. Puthoff ML, Saskowski D. Reliability and Responsiveness of Gait Speed, Five Times Sit to Stand, and Hand Grip Strength for Patients in Cardiac Rehabilitation. Cardiopulm Phys Ther J. 2013;24:31–7.

88. Fried LP, Tangen CM, Walston J, Newman AB, Hirsch C, Gottdiener J, et al. Frailty in Older AdultsEvidence for a Phenotype. J Gerontol A Biol Sci Med Sci. 2001;56:M146–57. 10.1093/gerona/56.3.M146.

89. Thomas JD, Edvardsen T, Abraham T, Appadurai V, Badano L, Banchs J, et al. Clinical Applications of Strain Echocardiography: A Clinical Consensus Statement From the American Society of Echocardiography Developed in Collaboration With the European Association of Cardiovascular Imaging of the European Society of Cardiology. Journal of the American Society of Echocardiography. 2025;38:985–1020. 10.1016/j.echo.2025.07.007.

90. Nagueh SF, Sanborn DY, Oh JK, Anderson B, Billick K, Derumeaux G, et al. Recommendations for the Evaluation of Left Ventricular Diastolic Function by Echocardiography and for Heart Failure With Preserved Ejection Fraction Diagnosis: An Update From the American Society of Echocardiography. Journal of the American Society of Echocardiography. 2025;38:537–69. 10.1016/j.echo.2025.03.011.

91. Taub CC, Stainback RF, Abraham T, Forsha D, Garcia-Sayan E, Hill JC, et al. Guidelines for the Standardization of Adult Echocardiography Reporting: Recommendations From the American Society of Echocardiography. Journal of the American Society of Echocardiography. 2025;38:735–74. 10.1016/j.echo.2025.06.001.

92. American College of Sports Medicine AC of SM. ACSM’s Guidelines for Exercise Testing and Prescription, 11th ed. Lippincott Williams & Wilkins; 2020.

93. Beattie P, Isaacson K, Riddle DL, Rothstein JM. Validity of derived measurements of leg-length differences obtained by use of a tape measure. Phys Ther. 1990;70:150–7. 10.1093/ptj/70.3.150.

94. Lloyd-Jones DM, Allen NB, Anderson CAM, Black T, Brewer LC, Foraker RE, et al. Life’s Essential 8: Updating and Enhancing the American Heart Association’s Construct of Cardiovascular Health: A Presidential Advisory From the American Heart Association. Circulation. 2022;146:e18–43. 10.1161/CIR.0000000000001078.

95. Zigmond AS, Snaith RP. The Hospital Anxiety and Depression Scale. Acta Psychiatrica Scandinavica. 1983;67:361–70. 10.1111/j.1600-0447.1983.tb09716.x.

96. Lemay KR, Tulloch HE, Pipe AL, Reed JL. Establishing the Minimal Clinically Important Difference for the Hospital Anxiety and Depression Scale in Patients With Cardiovascular Disease. J Cardiopulm Rehabil Prev. 2018. 10.1097/HCR.0000000000000379.

97. Wolfsgruber S, Jessen F, Koppara A, Kleineidam L, Schmidtke K, Frölich L, et al. Subjective cognitive decline is related to CSF biomarkers of AD in patients with MCI. Neurology. 2015;84:1261–8. 10.1212/WNL.0000000000001399.

98. Cohen S, Kamarck T, Mermelstein R. A Global Measure of Perceived Stress. Journal of Health and Social Behavior. 1983;24:385–96. 10.2307/2136404.

99. Russell DW. UCLA Loneliness Scale (Version 3): Reliability, Validity, and Factor Structure. Journal of Personality Assessment. 1996;66:20–40. 10.1207/s15327752jpa6601_2.

100. Zimet GD, Dahlem NW, Zimet SG, Farley GK. The Multidimensional Scale of Perceived Social Support. Journal of Personality Assessment. 1988;52:30–41. 10.1207/s15327752jpa5201_2.

101. Martín-Albo J, Núñez JL, Navarro JG, Grijalvo F. The Rosenberg Self-Esteem Scale: Translation and Validation in University Students. The Spanish Journal of Psychology. 2007;10:458–67. 10.1017/S1138741600006727.

102. Lawton MP, Brody EM. Assessment of older people: self-maintaining and instrumental activities of daily living. Gerontologist. 1969;9:179–86.

103. Mahoney FI, Barthel DW. FUNCTIONAL EVALUATION: THE BARTHEL INDEX. Md State Med J. 1965;14:61–5.

104. Ambrosy AP, Parikh RV, Sung SH, Tan TC, Narayanan A, Masson R, et al. Analysis of Worsening Heart Failure Events in an Integrated Health Care System. JACC. 2022;80:111–22. 10.1016/j.jacc.2022.04.045.

105. Joensuu L, Koivunen K, Tynkkynen NP, Palviainen T, Kaprio J, Consortium F, et al. Genetic liability to sedentary behaviour and cardiovascular disease incidence in the FinnGen and HUNT cohorts. Br J Sports Med. 2025;59:783–90. 10.1136/bjsports-2024-109491.

106. Plaza-Florido A, Anguita-Ruiz A, Esteban FJ, Aguilera CM, Labayen I, Reitzner SM, et al. Integrated analysis of methylome and transcriptome responses to exercise training in children with overweight/obesity. Physiological Genomics. 2025;57:91–102. 10.1152/physiolgenomics.00059.2024.

107. Bangor A, Kortum ,Philip T., and Miller JT. An Empirical Evaluation of the System Usability Scale. International Journal of Human–Computer Interaction. 2008;24:574–94. 10.1080/10447310802205776.

108. Mellow ML, Blake HT, Ferguson T, Robins B, Dumuid D, Olds T, et al. ‘Small Steps’ towards improving 24-hour time-use behaviours to decrease the risk of dementia: protocol for a personalised, web-based randomised controlled trial in community-dwelling older adults. BMJ Open. 2025;15:e105643. 10.1136/bmjopen-2025-105643.

109. Mullen SP, Olson EA, Phillips SM, Szabo AN, Wójcicki TR, Mailey EL, et al. Measuring enjoyment of physical activity in older adults: invariance of the physical activity enjoyment scale (paces) across groups and time. Int J Behav Nutr Phys Act. 2011;8:103. 10.1186/1479-5868-8-103.

110. Weyland S, Kaushal N, Fritsch J, Strauch U, Jekauc D. Validation and invariance testing of the English Short Physical activity enjoyment scale. PLOS ONE. 2024;19:e0313626. 10.1371/journal.pone.0313626.

111. Díaz-Morales JF, Esteban-Gonzalo S, Martín-María N, Puig-Navarro Y. Spanish adaptation of the Gender-Related Variables for Health Research (GVHR): Factorial Structure and Relationship with Health Variables. The Spanish Journal of Psychology. 2023;26:e25. 10.1017/SJP.2023.25.

112. Moreau D. Best Practices in Handling Missing Data in Psychological Research. Advances in Methods and Practices in Psychological Science. 2026;9:25152459261444273. 10.1177/25152459261444273.

113. Stens NA, Bakker EA, Mañas A, Buffart LM, Ortega FB, Lee D, et al. Relationship of Daily Step Counts to All-Cause Mortality and Cardiovascular Events. Journal of the American College of Cardiology. 2023;82:1483–94. 10.1016/j.jacc.2023.07.029.

114. del Pozo Cruz B, Ahmadi M, Sabag A, Saint Maurice PF, Lee I-M, Stamatakis E. Step Accumulation Patterns and Risk for Cardiovascular Events and Mortality Among Suboptimally Active Adults. Ann Intern Med. 2025;178:1718–27. 10.7326/ANNALS-25-01547.

115. Ding D, Nguyen B, Nau T, Luo M, Cruz B del P, Dempsey PC, et al. Daily steps and health outcomes in adults: a systematic review and dose-response meta-analysis. The Lancet Public Health. 2025;10:e668–81. 10.1016/S2468-2667(25)00164-1.

116. Mounsey LA, Guo M, Lau ES, Ho JE. Exercise Training in Heart Failure: Clinical Benefits and Mechanisms. Circulation Research. 2025;137:273–89. 10.1161/CIRCRESAHA.124.325533.

117. Majka DS, Chang RW, Vu T-HT, Palmas W, Geffken DF, Ouyang P, et al. Physical activity and high-sensitivity C-reactive protein: the multi-ethnic study of atherosclerosis. Am J Prev Med. 2009;36:56–62. 10.1016/j.amepre.2008.09.031.

118. Auld JP, Thompson EA, Dougherty CM. Heart Failure Symptoms Improve With More Intense Physical Activity. Biological Research For Nursing. 2024;:10998004241290827. 10.1177/10998004241290827.

119. Jehn M, Schmidt-Trucksäss A, Schuster T, Weis M, Hanssen H, Halle M, et al. Daily walking performance as an independent predictor of advanced heart failure: Prediction of exercise capacity in chronic heart failure. American Heart Journal. 2009;157:292–8. 10.1016/j.ahj.2008.10.006.

120. Blumenthal JA, Babyak MA, O’Connor C, Keteyian S, Landzberg J, Howlett J, et al. Effects of Exercise Training on Depressive Symptoms in Patients With Chronic Heart Failure: The HF-ACTION Randomized Trial. JAMA. 2012;308:465–74. 10.1001/jama.2012.8720.

121. Flynn KE, Piña IL, Whellan DJ, Lin L, Blumenthal JA, Ellis SJ, et al. Effects of Exercise Training on Health Status in Patients With Chronic Heart Failure: HF-ACTION Randomized Controlled Trial. JAMA. 2009;301:1451–9. 10.1001/jama.2009.457.

122. Santas E, Villar S, Palau P, Llàcer P, de la Espriella R, Miñana G, et al. High-sensitivity C-reactive protein and risk of clinical outcomes in patients with acute heart failure. Sci Rep. 2024;14:21672. 10.1038/s41598-024-72137-0.

123. Cannon JA, Moffitt P, Perez-Moreno AC, Walters MR, Broomfield NM, McMurray JJV, et al. Cognitive Impairment and Heart Failure: Systematic Review and Meta-Analysis. Journal of Cardiac Failure. 2017;23:464–75. 10.1016/j.cardfail.2017.04.007.

124. Testai FD, Gorelick PB, Chuang P-Y, Dai X, Furie KL, Gottesman RF, et al. Cardiac Contributions to Brain Health: A Scientific Statement From the American Heart Association. Stroke. 2024;55:e425–38. 10.1161/STR.0000000000000476.

125. Scheitz JF, Villringer A, Mikail N, Gebhard C, Endres M. Bidirectional brain–heart interactions in health and disease. Nat Rev Neurol. 2026;22:209–25. 10.1038/s41582-025-01180-w.

126. Tucker WJ, Beaudry RI, Liang Y, Clark AM, Tomczak CR, Nelson MD, et al. Meta-analysis of Exercise Training on Left Ventricular Ejection Fraction in Heart Failure with Reduced Ejection Fraction: A 10-year Update. Progress in Cardiovascular Diseases. 2019;62:163–71. 10.1016/j.pcad.2018.08.006.

127. Guimarães GV, Chizzola PR, Moraes D’Avila V, Silva PRS, Alves LS, Bocchi EA. Exercise Training Improves Cognitive Function and Neurovascular Control: A Secondary Analysis of the Exercise Training in Heart Failure With Reduced Ejection Fraction and Permanent Atrial Fibrillation: A Randomized Clinical Trial. Circulation: Arrhythmia and Electrophysiology. 2024;17:e013193. 10.1161/CIRCEP.124.013193.

