## Supplementary material for "Effects of a step-based physical activity program compared with usual care on functional capacity and heart-brain outcomes in individuals with heart failure with reduced ejection fraction: protocol for the STEP-IN multicenter randomized controlled trial": suppl. 1

### Supplemental Material 1. SPIRIT 2025 guidelines and the WHO Trial Registration Data Set checklists.

#### SPIRIT 2025 checklist of items to address in a randomized trial protocol*

| Section / Topic | No | SPIRIT 2025 checklist item description | Reported on page no. |
| --- | --- | --- | --- |
| **Administrative information** | | | |
| Title and structured summary | 1a | Title stating the trial design, population, and interventions, with identification as a protocol | 1 |
| | 1b | Structured summary of trial design and methods, including items from the World Health Organization Trial Registration Data Set | Attached to SPIRIT checklist doc. |
| Protocol version | 2 | Version date and identifier | 2 |
| Roles and responsibilities | 3a | Names, affiliations, and roles of protocol contributors | 2, 62 |
| | 3b | Name and contact information for the trial sponsor | 2 |
| | 3c | Role of trial sponsor and funders in design, conduct, analysis, and reporting of trial; including any authority over these activities | 61, 62 |
| | 3d | Composition, roles, and responsibilities of the coordinating site, steering committee, endpoint adjudication committee, data management team, and other individuals or groups overseeing the trial, if applicable | N/A |
| **Open science** | | | |
| Trial registration | 4 | Name of trial registry, identifying number (with URL), and date of registration. If not yet registered, name of intended registry | 4 |
| Protocol and statistical analysis plan | 5 | Where the trial protocol and statistical analysis plan can be accessed | 10, 49, 60 |
| Data sharing | 6 | Where and how the individual de-identified participant data (including data dictionary), statistical code, and any other materials will be accessible | 20, 52-53, 60 |
| Funding and conflicts of interest | 7a | Sources of funding and other support (e.g., supply of drugs) | 61-62 |
| | 7b | Financial and other conflicts of interest for principal investigators and steering committee members | 60 |
| Dissemination policy | 8 | Plans to communicate trial results to participants, healthcare professionals, the public, and other relevant groups (e.g., reporting in trial registry, plain language summary, publication) | 52-53 |
| **Introduction** | | | |
| Background and rationale | 9a | Scientific background and rationale, including summary of relevant studies (published and unpublished) examining benefits and harms for each intervention | 6-7 |
| | 9b | Explanation for choice of comparator | 7-8 |

| | | | |
| --- | --- | --- | --- |
| Objectives | 10 | Specific objectives related to benefits and harms | 8-9 |
| **Methods: Patient and public involvement, trial design** | | | |
| Patient and public involvement | 11 | Details of, or plans for, patient or public involvement in the design, conduct, and reporting of the trial | 11-12 |
| Trial design | 12 | Description of trial design including type of trial (e.g., parallel group, crossover), allocation ratio, and framework (e.g., superiority, equivalence, non-inferiority, exploratory) | 9-10, 16, 49 |
| **Methods: Participants, interventions, and outcomes** | | | |
| Trial setting | 13 | Settings (e.g., community, hospital) and locations (e.g., countries, sites) where the trial will be conducted | 13-14 |
| Eligibility criteria | 14a | Eligibility criteria for participants | 12-13 (table 1) |
| | 14b | If applicable, eligibility criteria for sites and for individuals who will deliver the interventions (e.g., surgeons, physiotherapists) | 20 |
| Intervention and comparator | 15a | Intervention and comparator with sufficient details to allow replication including how, when, and by whom they will be administered. If relevant, where additional materials describing the intervention and comparator (e.g., intervention manual) can be accessed | 17-27 |
| | 15b | Criteria for discontinuing or modifying allocated intervention/comparator for a trial participant (e.g., drug dose change in response to harms, participant request, or improving/worsening disease) | 24, 29 |
| | 15c | Strategies to improve adherence to intervention/comparator protocols, if applicable, and any procedures for monitoring adherence (e.g., drug tablet return, sessions attended) | 26-27, 45-46 |
| | 15d | Concomitant care that is permitted or prohibited during the trial | 13 (table 1), 17-18 |
| Outcomes | 16 | Primary and secondary outcomes, including the specific measurement variable (e.g., systolic blood pressure), analysis metric (e.g., change from baseline, final value, time to event), method of aggregation (e.g., median, proportion), and time point for each outcome | 30-47, table 2 |
| Harms | 17 | How harms are defined and will be assessed (e.g., systematically, non-systematically) | 28, 43-44, 48-49 |
| Participant timeline | 18 | Time schedule of enrollment, interventions (including any run-ins and washouts), assessments, and visits for participants. A schematic diagram is highly recommended (see Figure) | 14-15, 20, 26, 28 |
| Sample size | 19 | How sample size was determined, including all assumptions supporting the sample size calculation | 13 |
| Recruitment | 20 | Strategies for achieving adequate participant enrollment to reach target sample size | 13-14 |
| **Methods: Assignment of interventions** | | | |
| Randomization: | | | |
| Sequence generation | 21a | Who will generate the random allocation sequence and the method used | 16-17 |

| | | | |
|---|---|---|---|
| | 21b | Type of randomization (simple or restricted) and details of any factors for stratification. To reduce predictability of a random sequence, other details of any planned restriction (e.g., blocking) should be provided in a separate document that is unavailable to those who enroll participants or assign interventions | 16 |
| Allocation concealment mechanism | 22 | Mechanism used to implement the random allocation sequence (e.g., central computer/telephone; sequentially numbered, opaque, sealed containers), describing any steps to conceal the sequence until interventions are assigned | 16-17 |
| Implementation | 23 | Whether the personnel who will enroll and those who will assign participants to the interventions will have access to the random allocation sequence | 17 |
| Blinding | 24a | Who will be blinded after assignment to interventions (e.g., participants, care providers, outcome assessors, data analysts) | 17 |
| | 24b | If blinded, how blinding will be achieved and description of the similarity of interventions | 17 |
| | 24c | If blinded, circumstances under which unblinding is permissible, and procedure for revealing a participant’s allocated intervention during the trial | 17 |
| **Methods: Data collection, management, and analysis** | | | |
| Data collection methods | 25a | Plans for assessment and collection of trial data, including any related processes to promote data quality (e.g., duplicate measurements, training of assessors) and a description of trial instruments (e.g., questionnaires, laboratory tests) along with their reliability and validity, if known. Reference to where data collection forms can be accessed, if not in the protocol | 30 (table 2), 52-53 |
| | 25b | Plans to promote participant retention and complete follow-up, including list of any outcome data to be collected for participants who discontinue or deviate from intervention protocols | 29-30 |
| Data management | 26 | Plans for data entry, coding, security, and storage, including any related processes to promote data quality (e.g., double data entry; range checks for data values). Reference to where details of data management procedures can be accessed, if not in the protocol | 52-53 |
| Statistical methods | 27a | Statistical methods used to compare groups for primary and secondary outcomes, including harms | 49-51 |
| | 27b | Definition of who will be included in each analysis (e.g., all randomized participants), and in which group | 50 |
| | 27c | How missing data will be handled in the analysis | 50 |
| | 27d | Methods for any additional analyses (e.g., subgroup and sensitivity analyses) | 50-52 |
| **Methods: Monitoring** | | | |
| Data monitoring committee | 28a | Composition of data monitoring committee (DMC); summary of its role and reporting structure; statement of whether it is independent from the sponsor and funder; conflicts of interest and reference to where further details about its charter can be found, if not in the protocol. Alternatively, an explanation of why a DMC is not needed | 52-53 |

| | | | |
|---|---|---|---|
| | 28b | Explanation of any interim analyses and stopping guidelines, including who will have access to these interim results and make the final decision to terminate the trial | 51-52 |
| Trial monitoring | 29 | Frequency and procedures for monitoring trial conduct. If there is no monitoring, give explanation | 53 |
| **Ethics** | | | |
| Research ethics approval | 30 | Plans for seeking research ethics committee/institutional review board approval | 10 |
| Protocol amendments | 31 | Plans for communicating important protocol modifications to relevant parties | 11, 52 |
| Consent or assent | 32a | Who will obtain informed consent or assent from potential trial participants or authorized proxies, and how | 10-1160 |
| | 32b | Additional consent provisions for collection and use of participant data and biological specimens in ancillary studies, if applicable | 11 |
| Confidentiality | 33 | How personal information about potential and enrolled participants will be collected, shared, and maintained in order to protect confidentiality before, during, and after the trial | 14, 52-53 |
| Ancillary and post-trial care | 34 | Provisions, if any, for ancillary and post-trial care, and for compensation to those who suffer harm from trial participation | 11 |

*We strongly recommend reading this checklist in conjunction with the SPIRIT 2025 Explanation and Elaboration and the SPIRIT 2025 Expanded Checklist for important clarifications on all the items. We also recommend reading relevant SPIRIT extensions. See www.consort-spirit.org

Citation: Chan A-W, Boutron I, Hopewell S, Moher D, Schulz KF, et al. SPIRIT 2025 statement: updated guideline for protocols of randomised trials. BMJ 2025;389:e081477. https://dx.doi.org/10.1136/bmj-2024-081477

© 2025 Chan A-W et al. This is an Open Access article distributed under the terms of the Creative Commons Attribution License (https://creativecommons.org/licenses/by/4.0/), which permits unrestricted use, distribution, and reproduction in any medium, provided the original work is properly cited.

#### Item 1b SPIRIT checklist 2025
#### World Health Organization Trial Registration Data Set

| Data Category | Trial information |
| --- | --- |
| Primary registry and trial identifying number | ClinicalTrials.gov, NCT07204834. |
| Date of registration in the primary registry | 2 October 2025 (first posted). |
| Secondary identifying numbers | SPID202300X148404IV0. |
| Source(s) of monetary or material support | PID2023-148404OB-I00, funded by MCIN/AEI/10.13039/501100011033. |
| Primary sponsor | Department of Physical Education and Sports, Faculty of Sport Sciences, Sport and Health University Research Institute (iMUDS), University of Granada (Granada, Spain). |
| Contact for public queries | Francisco B. Ortega, PhD<br>ortegaf@ugr.es.<br>+(34) 958 24 66 51<br><br>Department of Physical Education and Sports<br>Faculty of Sports Science, University of Granada<br>Carretera de Alfacar, 21. 18071. Granada (Spain) |
| Contact for scientific queries | Francisco B. Ortega, PhD<br>ortegaf@ugr.es.<br>+(34) 958 24 66 51<br><br>Department of Physical Education and Sports<br>Faculty of Sports Science, University of Granada<br>Carretera de Alfacar, 21. 18071. Granada (Spain) |
| Public title | A Physical Activity Program for People With Heart Failure. |
| Scientific title | A Step-Based Physical Activity Intervention in Patients With Heart Failure: The STEP-IN Randomized Controlled Trial. |
| Countries of recruitment | Spain |

| | |
| --- | --- |
| Health condition(s) or problem(s) studied | Chronic heart failure with reduced ejection fraction (left ventricular ejection fraction <50%). |
| Intervention(s) | **Intervention group:** A 9-month, remotely monitored step-based physical activity program with individualized goals for daily step count and time spent walking at a higher cadence. Goals are revised every two weeks based on activity during the preceding fortnight. The program uses wearable devices, graphical feedback through an online platform, standardized WhatsApp prompts, and in-person coaching. Participants also receive usual care. **Control group:** Usual care, including guideline-directed medical therapy, supplemented by an educational pamphlet and detailed assessments and reports on study outcomes. |
| Key inclusion and exclusion criteria | **Inclusion criteria:** Chronic heart failure with reduced ejection fraction (LVEF <50%) confirmed by echocardiography within the preceding six months, with medication stable at the highest tolerated dose for at least one month; NYHA functional class II or III, confirmed by clinical staff; and age ≥18 years. **Exclusion criteria:** signs or symptoms of decompensated heart failure in the last month; uncontrolled arrhythmia; limiting angina (grade III or IV); severe symptomatic aortic stenosis; persistent symptomatic hypotension; in the last 3 months: myocardial infarction, revascularization procedure (i.e., percutaneous coronary intervention, coronary artery bypass graft) or insertion of a cardiac device (e.g., implantable cardioverter defibrillator, bi-ventricular pacemaker); comorbid diagnosed conditions that either contraindicate physical activity or may adversely impact adherence to trial procedures, such as active malignancy, major depression or other significant psychiatric disorders, dementia, or significant hearing or visual impairment; inability to walk independently (i.e., requires assistive devices for ambulation); already participates in a clinical trial or plans to participate in other interventions that could affect this trial, such as cardiac rehabilitation, during the study period; both the participant and caregiver are unable to access a smartphone or internet, or have null technology literacy (i.e., unable to use WhatsApp or a simple Web page). |
| Study type | Interventional, two-arm parallel, single-blind multicenter randomized controlled trial. |
| Date of first enrollment | 8 October 2025. |
| Sample size | 200 participants. |

| | |
|---|---|
| Primary outcome(s) | Change in functional capacity measured with a 6-minute walk test (6MWT) from baseline to 9 months. The test is also administered at 3 and 12 months. |
| Key secondary outcome(s) | Change in patient-perceived heart failure-related symptoms and limitations measured with the Kansas City Cardiomyopathy Questionnaire - Clinical Summary Scale (KCCQ-CSS); change in systemic inflammation measured with blood-based high-sensitivity C-reactive protein (hs-CRP), Interleukin-6 (IL-6), Tumor Necrosis Factor-alpha (TNF-α), Interleukin-1 beta (IL-1β), Interleukin-10 (IL-10), and Interleukin-1 Receptor Antagonist (IL-RA); change in counts of steps measured with a StepWatch accelerometer as the total counts of steps/day; change in time spent at light, moderate and vigorous-intensity step cadence measured with a StepWatch accelerometer as minutes/day spent at light, moderate (main interest) and vigorous-intensity step cadence; change in peak cadence measured with a StepWatch accelerometer as the minute with the higher number of steps; and change in 24-hour movement behaviors: physical activity (primary behavior of interest), sedentary, and sleep metrics measured with a Matrix Activity Monitor . |
| Ethics review | The trial aligns with the principles of the Declaration of Helsinki and has been approved by the Provincial Ethics Committee of Granada, Spain, (#SICEIA-2025-001172, approval date: $4^{th}$ July 2025). |
| Individual trial participant data sharing statement | The protocol and statistical analyses plan will be shared open access. Data files including individual participant data (IPD) and their corresponding data dictionaries will be shared under restricted access and upon reasonable request (contact Prof. FB Ortega) due to privacy issues and GDPR regulations. IPD will be available for sharing under the "as open as possible, as closed as necessary" principle. The shared data files will be pseudonymized and include only participants who provided informed consent. IPD data will be available 12 months after the primary outcome paper is published, upon reasonable request. |
