## supplementary material 3 for "Effects of a step-based physical activity program compared with usual care on functional capacity and heart-brain outcomes in individuals with heart failure with reduced ejection fraction: protocol for the STEP-IN multicenter randomized controlled trial"

### Supplemental Material 3. Sample size and power calculations.

The sample size calculation was based on the planned primary analysis to test the intervention effects using constrained longitudinal data analysis (cLDA), following the approach proposed by Lu et al. (2009).[1] In cLDA, baseline and follow-up measurements are jointly modelled as dependent variables while constraining the population baseline mean to be equal across randomized treatment groups. Under this constraint, the between-group difference at follow-up is equivalent to the between-group difference in mean change from baseline.[1]

A between-group difference of 30m in 6-minute walk distance (6MWD) at 9 months was selected as the anticipated treatment effect. Importantly, there is no single universally accepted threshold for a minimal clinically important difference or clinically meaningful change in 6MWD in patients with heart failure. Different methods, populations and health outcomes have yielded substantially different estimates, and the optimal method for defining clinically meaningful change has not been established.[2] Previous estimates of clinically meaningful within-patient change have ranged widely. For example, Täger et al. reported minimal important differences of approximately 35m and 37m over 6- and 12-month follow-ups, respectively.[3] Shoemaker et al. reported values derived using different approaches and emphasized the variability across available estimates.[2] More recently, a JACC: Heart Failure position statement emphasized that clinically meaningful within-patient change (suggested to be 5m) and mean between-group treatment differences are distinct concepts and that many proposed clinically meaningful thresholds remain provisional.[4]

Accordingly, the 30m value was not interpreted as a definitive minimal clinically important difference, but rather as a plausible and clinically relevant mean between-group treatment effect. This assumption is supported by the magnitude of effects observed in previous randomized evidence. The ExTraMATCH II individual-participant-data meta-analysis reported a 21.0m between-group benefit of exercise-based cardiac rehabilitation at 12 months.[5] Ciani et al. reported a pooled between-group difference in change of 41.15m across 10 randomized trials of exercise-based cardiac rehabilitation in heart failure.[6] More recently, a meta-analysis of digital health interventions in chronic heart failure reported a pooled improvement of 18.74 m, increasing to 20.76m among comprehensive or hybrid telerehabilitation interventions.[7] The WATCHFUL trial,[8] which evaluated a 6-month lifestyle walking intervention in 202 patients with heart failure with reduced ejection fraction, reported an adjusted between-group difference of 7.4m in 6MWD, which was not statistically significant. However, STEP-IN incorporates a longer intervention period, structured coaching sessions, gammification to increase adherence and motivation, and most importantly, 6 months of the intervention are focused on increasing walking cadence (i.e. time at fast walking), which can have a larger effect on the 6MWT performance than interventions focused only on the total number of steps per day (i.e. intensity vs. volumen). Taken together, we believe that the specific features of the STEP-IN intervention support a larger effect than the one observed in the WATCHFUL trial and will be somewhat between the pooled effects observed in meta-analyses cited above that ranged from 20m to 41m. Therefore, an intervention effect on the 6MWT of 30m was considered a realistic and clinically meaningful target and was used for our power and sample size calculations.

A follow-up SD of 85m is expected for 6MWD. This estimation is based on the observed SD of the 6MWT at follow-up in several trials. In our previous Heart-Brain (patients with coronary heart disease)[9] and AGUEDA (older adults aged 65 to 80y)[10] trials also conducted in Granada, Spain, the follow-up SDs were 74.71 (n=90) and 73.67 (n=81), respectively. In the WATCHFUL trial, conducted in a sample of the same characteristics as ours (heart failure with reduced ejection fraction) the follow-up SD at 6 months was approximately 72m (estimated from the reported interquartile ranges). Of note, WATCHFUL excluded participants with a baseline 6MWD >450m, thereby restricting the range of functional capacity at study entry and potentially reducing the observed variability. Because STEP-IN does not apply this upper restriction as eligibility criteria, a follow-up SD of 85m was selected as a conservative planning value above that observed in these 3 trials cited.

A baseline-to-follow-up correlation of 0.75 was selected for our calculations. This value was supported by both published and own empirical data from previous trials. Ciani et al. used a correlation coefficient of 0.74, derived from the randomized trials included in their meta-analysis, to estimate missing SDs of change from baseline to follow-up.[6] In addition, the empirical baseline-to-follow-up correlations for 6MWD observed in our Heart-Brain[9] and AGUEDA[10] trials were 0.74 and 0.76, respectively. A value of 0.75 was therefore considered well supported by both external evidence and own data.

An 80% retention rate at the 9-month follow-up was assumed to allow for potential loss of primary outcome data due to withdrawal, hospitalization, clinical deterioration, death, or inability to complete the follow-up assessment in this population. Given the 9-month follow-up period, a 20% attrition allowance was considered a prudent planning assumption.

For a design comprising one baseline and one post-baseline assessment, Lu et al. show that the variance of the estimated between-group treatment difference under cLDA can be expressed as

$$\text{Var}(\widehat{\Delta}) = \left(\frac{1}{n_0} + \frac{1}{n_1}\right)\sigma_{\text{post}}^2(1 - \rho^2)$$

where $n_0$ and $n_1$ are the effective sample sizes in the two randomized groups, $\sigma_{\text{post}}$ is the SD of the outcome at follow-up, and $\rho$ is the baseline-to-follow-up correlation.[1] Accordingly, the relevant conditional SD of the follow-up outcome given baseline is

$$\sigma_{\text{post}|\text{baseline}} = \sigma_{\text{post}}\sqrt{1 - \rho^2}$$

Using the assumed follow-up SD of 85 m and baseline-to-follow-up correlation of 0.75 yielded

$$85\sqrt{1 - 0.75^2} = 56.22 \text{ m}$$

Following the practical procedure described by Lu et al., this conditional SD was then used in a standard two-sample t-test-based sample size calculation with an anticipated between-group difference of 30 m, a two-sided alpha level of 0.05, and 90% statistical power.[1] This yielded an effective sample size requirement of approximately 74.8 participants per group.

Assuming 80% retention at the 9-month follow-up, corresponding to 20% missing follow-up data, the required number of participants to be randomized was calculated as

$$\frac{74.8}{0.80} = 93.5$$

participants per group. Rounding up resulted in a minimum required sample size of 94 participants per group, or 188 participants in total. A final recruitment target of 200 participants (100 per group) was therefore selected, providing a small margin above the estimated minimum requirement. Under these assumptions, a total randomized sample of 200 participants corresponds to approximately 91.8% power.

The calculation assumes 1:1 treatment allocation, a common follow-up variance across randomized groups, a baseline-to-9-month correlation of 0.75, and post-baseline missing data compatible with a missing-at-random mechanism, under which likelihood-based cLDA provides valid inference.[1, 11]

Sensitivity analyses were performed to assess the robustness of the planned sample size of 200 participants under alternative plausible assumptions for the treatment effect, follow-up variability, baseline-to-follow-up correlation, and retention.

**Table 1. Statistical power (%) under alternative assumptions with N = 200 randomized participants.**

| Treatment effect (m) | Follow-up SD (m) | r = 0.70 Retention 80% | r = 0.70 Retention 85% | r = 0.75 Retention 80% | r = 0.75 Retention 85% | r = 0.80 Retention 80% | r = 0.80 Retention 85% |
| --- | --- | --- | --- | --- | --- | --- | --- |
| 25 | 85 | 73.5 | 76.1 | 79.8 | 82.2 | 86.9 | 88.8 |
| 25 | 100 | 59.5 | 62.1 | 66.1 | 68.8 | 74.5 | 77.1 |
| 30 | 85 | 87.4 | 89.3 | **91.8** | 93.3 | 95.9 | 96.8 |
| 30 | 100 | 75.2 | 77.7 | 81.4 | 83.6 | 88.2 | 90.0 |
| 35 | 85 | 95.2 | 96.2 | 97.5 | 98.1 | 99.1 | 99.4 |
| 35 | 100 | 86.9 | 88.8 | 91.4 | 92.9 | 95.6 | 96.6 |

Power was calculated assuming N=200 randomized participants, a two-sided $\alpha=0.05$, and the conditional follow-up variance according to the Lu et al. approach.[1] The primary planning scenario was $\Delta=30$m, follow-up SD=85m, baseline-to-follow-up correlation=0.75, and 80% retention, highlighted in the table with a square.

Importantly, under a more conservative scenario assuming a follow-up SD of 100 m, while maintaining a 30-m treatment effect, a baseline-to-follow-up correlation of 0.75, 80% retention, and N=200 randomized participants, statistical power remained approximately 81.4%.

Because the final recruitment target was fixed at 200 participants, an additional sensitivity analysis was conducted to estimate the smallest between-group difference in 6MWD detectable with 80% statistical power under alternative assumptions for follow-up variability, baseline-to-follow-up correlation, and retention. This analysis complements the power-based sensitivity analysis by expressing the robustness of the planned sample size in terms of the detectable treatment effect.

**Table 2. Minimum detectable between-group difference in 6MWD (m) with 80% statistical power.**

| Follow-up SD (m) | $r = 0.70$ Retention = 80% | $r = 0.70$ Retention = 85% | $r = 0.75$ Retention = 80% | $r = 0.75$ Retention = 85% | $r = 0.80$ Retention = 80% | $r = 0.80$ Retention = 85% |
| --- | --- | --- | --- | --- | --- | --- |
| 85 | 27.1 | 26.2 | 25.1 | 24.3 | 22.7 | 22.0 |
| 100 | 31.8 | 30.9 | 29.5 | 28.6 | 26.7 | 25.9 |

Values represent the between-group difference in 6MWD (m) detectable with 80% statistical power. All calculations assume $N = 200$ randomized participants, 1:1 allocation, two-sided alpha = 0.05, and the conditional follow-up variance based on the Lu et al. approach.

#### References


1. Lu K, Mehrotra DV, Liu G. Sample size determination for constrained longitudinal data analysis. *Stat Med*. 2009;28(4):679-699. doi:10.1002/sim.3507

2. Shoemaker MJ, Curtis AB, Vangsnes E, Dickinson MG. Triangulating Clinically Meaningful Change in the Six-minute Walk Test in Individuals with Chronic Heart Failure: A Systematic Review. *Cardiopulm Phys Ther J*. 2012;23(3):5-15. doi:10.1097/01823246-201223030-00002

3. Täger T, Hanholz W, Cebola R, et al. Minimal important difference for 6-minute walk test distances among patients with chronic heart failure. *Int J Cardiol*. 2014;176(1):94-98. doi:10.1016/j.ijcard.2014.06.035

4. Yehya A, Hahn R, Borlaug B, et al. Defining Clinically Meaningful Within-Patient Changes in Heart Failure. *JACC Heart Fail*. 2026;14(10):103310. doi:10.1016/j.jchf.2026.103310

5. Taylor RS, Walker S, Smart NA, et al. Impact of Exercise Rehabilitation on Exercise Capacity and Quality-of-Life in Heart Failure. *J Am Coll Cardiol*. 2019;73(12):1430-1443. doi:10.1016/j.jacc.2018.12.072

6. Ciani O, Piepoli M, Smart N, et al. Validation of Exercise Capacity as a Surrogate Endpoint in Exercise-Based Rehabilitation for Heart Failure. *JACC Heart Fail*. 2018;6(7):596-604. doi:10.1016/j.jchf.2018.03.017

7. Meng Z, Li J, Yang J, et al. Digital Health Technology for Improving Physical Function in Adults With Chronic Heart Failure: Systematic Review and Meta-Analysis of Randomized Controlled Trials. *J Med Internet Res*. 2026;28:e91820-e91820. doi:10.2196/91820

8. Vetrovsky T, Siranec M, Frybova T, et al. Lifestyle Walking Intervention for Patients With Heart Failure With Reduced Ejection Fraction: The WATCHFUL Trial. *Circulation*. 2024;149(3):177-188. doi:10.1161/CIRCULATIONAHA.123.067395

9. Toval A, Solis-Urra P, Bakker EA, et al. Exercise and brain health in patients with coronary artery disease: study protocol for the HEART-BRAIN randomized controlled trial. *Front Aging Neurosci*. 2024;16:1437567. doi:10.3389/fnagi.2024.1437567

10. Solis-Urra P, Molina-Hidalgo C, García-Rivero Y, et al. Active Gains in brain Using Exercise During Aging (AGUEDA): protocol for a randomized controlled trial. *Front Hum Neurosci*. 2023;17:1168549. doi:10.3389/fnhum.2023.1168549

11. Coffman CJ, Edelman D, Woolson RF. To condition or not condition? Analysing “change” in longitudinal randomised controlled trials. *BMJ Open*. 2016;6(12):e013096. doi:10.1136/bmjopen-2016-013096
