## Supplementary material for "Effects of a step-based physical activity program compared with usual care on functional capacity and heart-brain outcomes in individuals with heart failure with reduced ejection fraction: protocol for the STEP-IN multicenter randomized controlled trial": suppl. 4

### Supplemental Material 4. Rationale for the definition of valid days.

Wearable-based trials often define valid wear days by combining minimum wear time and minimum steps and then aggregating these into valid weeks. A systematic review of reporting practices in wearable physical activity research found that the most common criterion to define valid days is ≥10 hours of wear time [1]. Orstad et al. used, in a 100-day behavioral weight-loss intervention, a heart-rate-based criterion (≥10 hours of continuous heart rate data, allowing 90-minute gaps) and a step-based criterion (≥1000 steps/day), and defined valid week as ≥4 valid days [2]. Chu et al. required ≥10 hours of concurrent Fitbit and ActiGraph wear time plus ≥1500 steps to define valid days in free-living adults in a 7-day study to compare both devices [3]. Fitbit-based interventions (12-16 weeks) have often used around 10h/day of recorded data as criterion for a valid day, reporting around 80-90% valid-day adherence over 3-4 months [4,5]. Given the characteristics of the STEP-IN intervention (its longer duration, the exclusive use of a wrist-worn consumer device, and a clinically fragile population with HF), it appears reasonable to slightly relax the wear-time and step-count requirements to reduce the loss of more vulnerable patients, while still allowing meaningful interpretation of physical activity levels over 9 months. In this context, combining an 8-hour wear threshold and a 500-step minimum is aligned with previous validity criteria, but better reflects the practical constraints of long-term monitoring in HF, where symptoms fluctuations and barriers to physical activity are common.

#### References


1. Chan A, Chan D, Lee H, Ng CC, Yeo AHL. Reporting adherence, validity and physical activity measures of wearable activity trackers in medical research: a systematic review. Int J Med Inform. 2022;160:104696. doi:10.1016/j.ijmedinf.2022.104696.

2. Orstad SL, Gerchow L, Patel NR, Reddy M, Hernandez C, Wilson DK, et al. Defining valid activity monitor data: a multimethod analysis of weight-loss intervention participants’ barriers to wear and first 100 days of physical activity. Informatics (Basel). 2021;8(2):39. doi:10.3390/informatics8020039

3. Chu AHY, Ng SHX, Paknezhad M, Gauterin A, Koh D, Brown MS, et al. Comparison of wrist-worn Fitbit Flex and waist-worn ActiGraph for measuring steps in free-living adults. PLoS One. 2017;12(2):e0172535. doi:10.1371/journal.pone.0172535.

4. Cadmus-Bertram L, Marcus BH, Patterson RE, Parker BA, Morey BL. Use of the Fitbit to measure adherence to a physical activity intervention among overweight or obese, postmenopausal women: self-monitoring trajectory during 16 weeks. JMIR Mhealth Uhealth. 2015;3(4):e96. doi:10.2196/mhealth.4229.

5. Hartman SJ, Nelson SH, Weiner LS. Patterns of Fitbit use and activity levels throughout a physical activity intervention: exploratory analysis from a randomized controlled trial. JMIR Mhealth Uhealth. 2018;6(2):e29. doi:10.2196/mhealth.8503.
