## Supplementary material for "Effects of a step-based physical activity program compared with usual care on functional capacity and heart-brain outcomes in individuals with heart failure with reduced ejection fraction: protocol for the STEP-IN multicenter randomized controlled trial": suppl. 5

### Supplemental Material 5. Detailed methodology for step-cadence goal progression

#### 1. When is a step-cadence goal considered achieved?

A step-cadence goal is considered ‘achieved’ when the participant reaches the prescribed goal with a margin of 1 min/day, based on the median daily minutes accumulated at the prescribed cadence over the preceding 2-week period (e.g., when the goal is 10 min/day at 90 steps/min, if the participant has a median of ≥9 min/day at 90 steps/min, they have reached the goal).

#### 2. Initial step-cadence target

Participants are assigned to one of five initial scenarios according to the cadence observed during weeks 11 to 12 of the intervention (**see Table S1**).

**Table S1. Step cadence scenarios with their corresponding initial cadence targets.**

| Scenario | Median cadence during weeks 11-12 | Initial prescribed cadence target |
| --- | --- | --- |
| **1** | ≥80 steps/min for <15 min/day<br>and<br>≥90 steps/min for <5 min/day | ≥80 steps/min |
| **2** | ≥80 steps/min for ≥15 min/day<br>or<br>≥90 steps/min for ≥5 min/day | ≥90 steps/min |
| **3** | ≥90 steps/min for ≥15 min/day<br>or<br>≥100 steps/min for ≥5 min/day | ≥100 steps/min |
| **4** | ≥100 steps/min for ≥45 min/day | ≥110 steps/min |
| **5** | ≥110 steps/min for ≥45 min/day | 120 steps/min |

#### 3. Scenario-specific progression

Step cadence progression follows an individualized graded approach using 5-min/day increments every 2 weeks, rounded to the nearest multiple of 5, when the goal is achieved. For instance, a participant engages in 6 minutes/day at ≥100 steps/min for two weeks, the next goal is set as 10 min/day at ≥100 steps/min (6+5=11, which is rounded to 10). A similar progression would be prescribed for the following weeks, as long as the goal is achieved. Notably, when a participant progresses from one cadence threshold to the next, the new goal is calculated based on the median daily minutes accumulated at the newest cadence level during the preceding 2 weeks.

**Scenario 1**: the goals focus on minutes/day at ≥80 steps/min. Once the participant achieves either ≥15 min/day at ≥80 steps/min or ≥5 min/day at ≥90 steps/min, progression moves to Scenario 2. Example: if a participant achieves 15 min/day at ≥80 steps/min and, during the same 2-week period, accumulates a median of 6 min/day at ≥90 steps/min, the next goal becomes 10 min/day at ≥90 steps/min.

**Scenario 2**: the goals focus on minutes/day at ≥90 steps/min. Once the participant achieves either ≥15 min/day at ≥90 steps/min or ≥5 min/day at ≥100 steps/min, progression moves to Scenario 3. Example: if a participant achieves 15 min/day at ≥90 steps/min and, during the same 2-week period, accumulates a median of 5 min/day at ≥100 steps/min, the next goal becomes 10 min/day at ≥100 steps/min.

**Scenario 3**: the goals focus on minutes/day at ≥100 steps/min. Since ≥100 steps/min generally represent moderate-intensity PA in adults [1,2], participants are encouraged to accumulate additional minutes at this cadence (≥45 min/day at ≥100 steps/min) before progressing to Scenario 4. Example: if a participant achieves 45 min/day at ≥100 steps/min and, during the same 2-week period, accumulates a median of 26 min/day at ≥110 steps/min, the next goal becomes 30 min/day at ≥110 steps/min.

**Scenario 4**: the goals focus on minutes/day at ≥110 steps/min. Once the participant achieves ≥45 min/day at ≥110 steps/min, progression moves to Scenario 5. Example: if a participant achieves

45min/day at ≥110 steps/min and, during the same 2-week period, accumulates a median of 25 min/day at 120 steps/min, the next goal becomes 30 min/day at 120 steps/min.

**Scenario 5**: the goals focus on minutes/day at 120 steps/min. Once the participant reaches ≥45 min/day at 120 steps/min, that volume is maintained. Example: if a participant accumulates a median of 46 min/day at 120 steps/min, the subsequent goal remains 45 min/day at 120 steps/min.

#### References


1. Tudor-Locke C, Han H, Aguiar EJ, Barreira TV, Jr JMS, Kang M, et al. How fast is fast enough? Walking cadence (steps/min) as a practical estimate of intensity in adults: a narrative review. Br J Sports Med. 2018;52:776–88. https://doi.org/10.1136/bjsports-2017-097628.

2. Tudor-Locke C, Mora-Gonzalez J, Ducharme SW, Aguiar EJ, Schuna JM, Barreira TV, et al. Walking cadence (steps/min) and intensity in 61–85-year-old adults: the CADENCE-Adults study. Int J Behav Nutr Phys Act. 2021;18:129. https://doi.org/10.1186/s12966-021-01199-4.
