## Supplementary material for "Effects of a step-based physical activity program compared with usual care on functional capacity and heart-brain outcomes in individuals with heart failure with reduced ejection fraction: protocol for the STEP-IN multicenter randomized controlled trial": suppl. 6

### Supplemental Material 6. The STEP-IN Wearable Data Management App

#### 1. Physical Activity Intervention module

Graded goal setting is operationalized using the STEP-IN Wearable Data Management App (https://github.com/PROFITH/stepinWearable). The application provides a standardized interface for researchers to implement the biweekly intervention workflow, ensuring that individualized step count and cadence goals are updated consistently across participants and timepoints.

Every two weeks, researchers download the step data from the STEP-IN platform and import the corresponding files into the STEP-IN app. For each participant, the researcher selects the 14-day analysis window, after which the application provides interactive plots of step counts and step cadence (i.e., minutes at a specific cadence) (see **Figure S1**). These visualizations enable researchers to inspect participants’ recent physical activity levels and contextualize goal progression decisions before sending feedback to participants.

The application applies the pre-specified data-processing and decision rules embedded in the STEP-IN protocol, including: (i) identifies whether the available step data are sufficient to evaluate the participant’s performance during the selected two-week period and, thus, inform the upcoming step goal (data is considered valid if $\geq 8$ h of heart rate data per day, for at least 7 days during the two-week period); (ii) determines whether the previous step count and/or cadence goals were achieved (Yes/No); and, (iii) applies the corresponding progression rules, proposing updated goals for the following two weeks. In addition to goal calculation, the application automatically shows a standardized motivational message summarizing the participant’s recent performance and communicating the updated goals (**see Figure S2**). If applicable, streak goals are also shown. The message is reviewed and may be slightly modified manually by the researcher to tailor it to the participant’s context and health status.

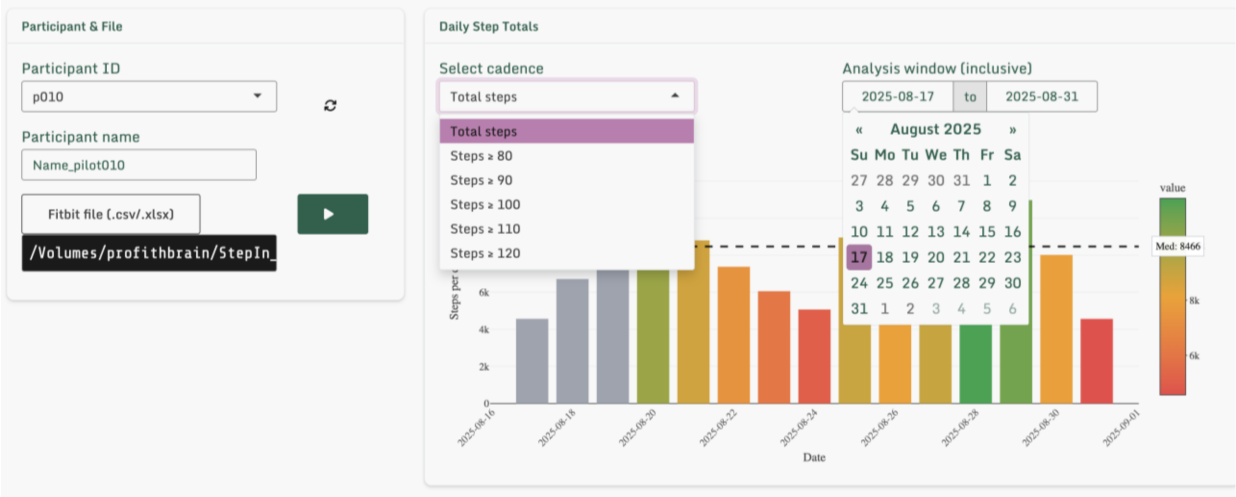


**Figure S1. STEP-IN Wearable Data Management App interface to select the participant, the 14-day analysis-window and to visualize daily step counts and cadence-related minutes.**

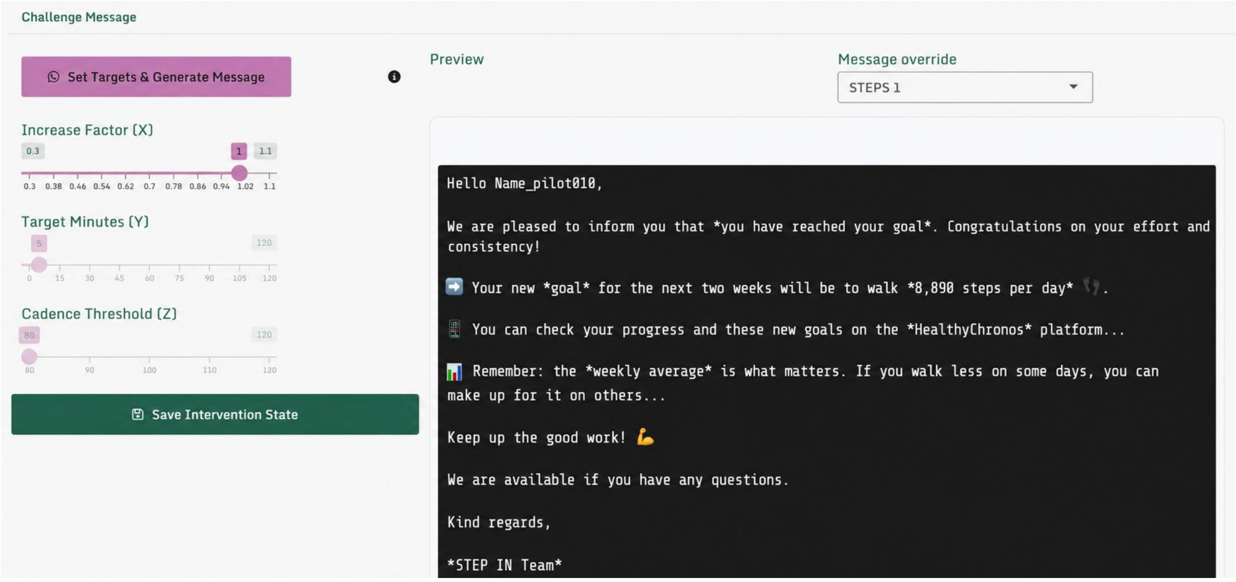


**Figure S2. STEP-IN Wearable Data Management App interface that generates standardized motivational messages and updated goals based on the participant data.**

Finally, the application saves a data record for each participant and for each 14-day window. After the researcher reviews the proposed outputs, the updated data record is saved, including the participant’s goal history, goal achievement status, individualized targets, and detailed step count and cadence data. This functionality ensures that each decision is traceable. Thus, the STEP-IN Wearable Data Management Application acts as the central operational tool for translating Fitbit-derived data into individualized, rule-based goal setting through the 9-month intervention.

#### 2. Steps and 24h movement behaviors assessment module

Objective assessment of steps and 24h movement behaviors is a secondary outcome in the STEP-IN trial. Raw accelerometry data collected with the StepWatch 5 and Matrix 003 devices require standardized processing and quality control procedures to ensure data integrity, traceability, and comparability across participants and assessment timepoints. This data processing is operationalized using the STEP-IN Wearable Data Management App (https://github.com/PROFITH/stepinWearable). The application allows the researchers to preprocess Matrix and StepWatch files, visualize accelerometry data, overlay the participant’s sleep diary, and perform the first quality control check before subsequent analyses. Matrix data are processed using GGIR package [1] in R. GGIR is useful for standardizing the processing of raw accelerometry data and generating harmonized outputs that can be saved for visual inspection and subsequent analyses. When Matrix, StepWatch and sleep diary data are imported into the application, the researchers visually inspect the sleep diary segments overlaid on the accelerometry time series (**see Figure S3**). This step is used to verify whether the sleep and wake-up times reported by the participant are consistent with the accelerometry data, and to correct any evident discrepancies before saving the final sleep diary file used for Matrix processing.

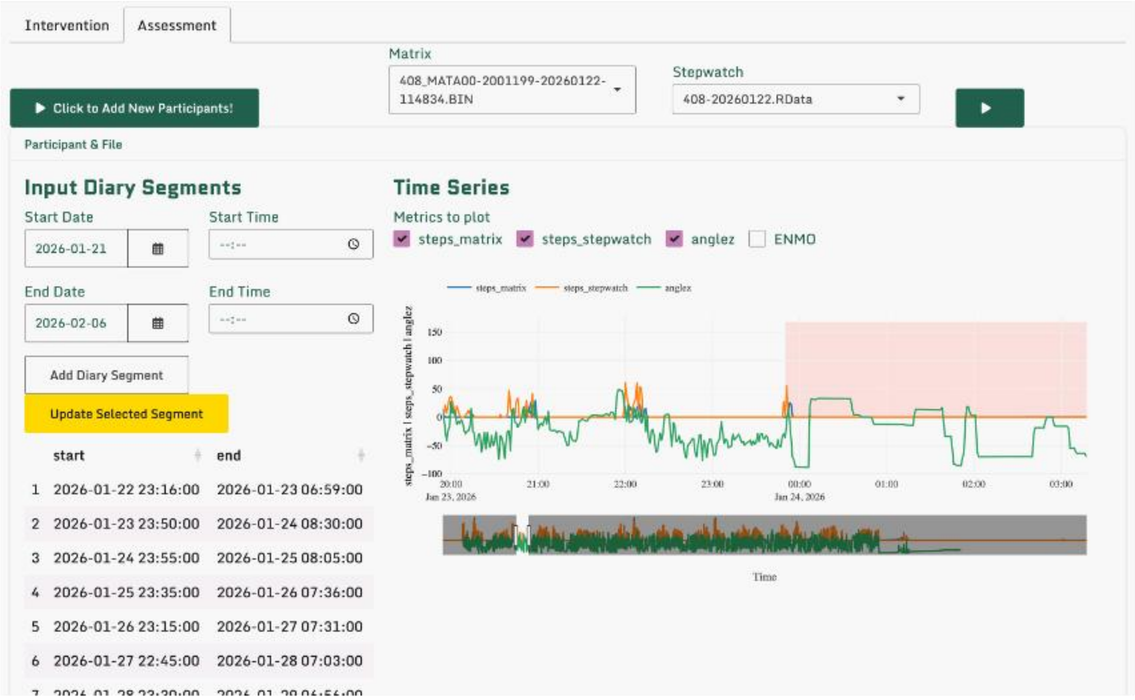


**Figure S3. STEP-IN Wearable Data Management App interface to visually inspect the sleep diary segments overlaid on the accelerometry time series.**

#### References


1. Migueles JH, Rowlands AV, Huber F, Sabia S, Hees VT van. GGIR: A Research Community–Driven Open Source R Package for Generating Physical Activity and Sleep Outcomes From Multi-Day Raw Accelerometer Data. *J Meas Phys Behav*. 2019;2(3):188-196. doi:10.1123/jmpb.2018-0063.
