## Supplementary material for "Effects of a step-based physical activity program compared with usual care on functional capacity and heart-brain outcomes in individuals with heart failure with reduced ejection fraction: protocol for the STEP-IN multicenter randomized controlled trial": suppl. 7

### Supplemental Material 7. Motivational badges and streak-based messages.

STEP-IN incorporates streak-based messages and motivational badges, which are sent alongside the regular intervention messages. Every two weeks, the research team checks if any participant has achieved streaks or badges using the STEP-IN Wearable Data Management App. Starting from the third intervention week, when a participant achieves a predefined target, the corresponding streak message or badge image is sent via WhatsApp.

#### Streak-based messages

A streak message is sent when a participant meets the step goal in two or more consecutive 2-week periods. If the participant is at the intervention phase when step-count and step-cadence goals are sent, both goals must be achieved for the streak to continue.

#### Motivational badges

Badges are awarded when predefined goals related to step count and cadence are achieved (see **Table S2**).

Cumulative step-count badges: when participants reach a predefined number of total accumulated steps during the 9-month intervention, including 200k, 600k, 1M, 2M and 3M steps.

Cadence-related badges: when participants achieve specific cadence milestones, including the first time that a cadence goal is met; when they meet five cadence goals; progression to a higher cadence level; and reaching $\geq 25$ minutes per day at a cadence of 100 steps/min. The latter is intended to indicate that, if this PA level is sustained across the week, the participant would meet the World Health Organization (WHO) recommendation of 150 to 300 min/week of moderate-intensity PA

[1]. When this badge is awarded, participants also receive an infographic summarizing the WHO PA guidelines for adults and older adults [1].

**Table S2. Motivational badges that may be sent to participants during the intervention.**

| Motivational badges | Pre-specified condition |
| --- | --- |
| 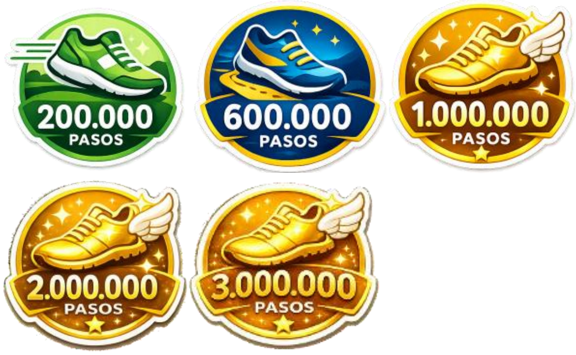  | Reach a total accumulated step count of 200.000, 600.000, 1.000.000, 2.000.000 and 3.000.000 respectively. |
| 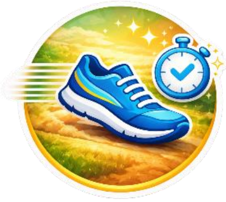 | Meet a cadence goal for the first time. |
| 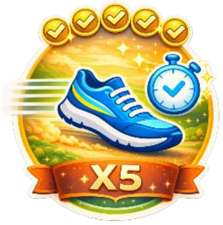  | Meet five cadence goals (no need to be consecutive). |
| 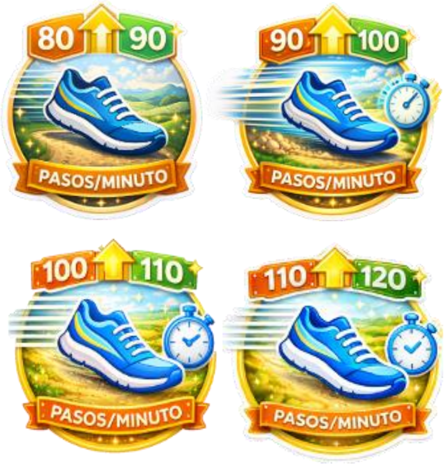  | Progress to a higher cadence level: increase from 80 to 90 steps/min, from 90 to 100 steps/min, from 100 to 110 steps/min and from 110 to 120 steps/min, respectively. |

| | |
| --- | --- |
| 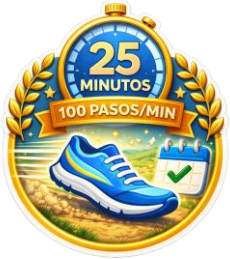  | Reach ≥ 25 minutes/day at a cadence of ≥ 100 steps/min (this indicates that the person meets the WHO physical activity guidelines, as this cadence has been considered equivalent to moderate-intensity physical activity). |

*The badges were generated by Artificial Intelligence using ChatGPT.*

#### References

1. Bull FC, Al-Ansari SS, Biddle S, Borodulin K, Buman MP, Cardon G, et al. World Health Organization 2020 guidelines on physical activity and sedentary behaviour. Br J Sports Med. 2020;54:1451–62. https://doi.org/10.1136/bjsports-2020-102955.
