## Supplementary material for "Effects of a step-based physical activity program compared with usual care on functional capacity and heart-brain outcomes in individuals with heart failure with reduced ejection fraction: protocol for the STEP-IN multicenter randomized controlled trial": suppl. 8

### Supplemental Material 8. MRI sequences used in the STEP-IN project.

| Sequence | Parameters | Acquisition time (min) | Outcome |
| --- | --- | --- | --- |
| T1-weighted MPRAGE structural | Sagittal, 0.8 mm isotropic resolution, TE/TI/TR = 2.31/1060/2400 ms, Field of View (FOV) 256 mm, 224 slices | 6’ | Brain structure |
| Resting state EPI | Resolution: 2.5 × 2.5 × 2.5 mm, TE/TR = 40/1000 ms, Multiband factor = 8 (CMRR EPI sequence [60–63]), 64 slices, 480 measurements | 5’ | Resting-state functional MRI |
| Diffusion weighted acquisition | Resolution: 2.0 × 2.0 × 2.0 mm, TE/TR = 95.6/2800 ms, Multiband factor = 4, b-values of 1500, 3000 s/mm2, 64 gradient directions | 8’ | White matter microstructure |
| 3D T2 TSE FLAIR | Sagittal, 1 mm isotropic resolution, Turbo spin echo, TE/TI/TR = 388, 2200, 6000 ms, non-selective inversion recovery | 7’ | White matter hyperintensities |
| 3D Turbo gradient spin-echo (TGSE) pCASL | Resolution: 3.1 × 3.1 × 2.5 mm, TE/TR = 23.64/4,300 ms, 48 slices, Labeling duration = 1500 ms, Multiple Post-labeling delay [500, 500, 1000,1000, 1500, 1500, 2000, 2000, 2000, 2500, 2500, 2500 ms], 4 segment readout, Background Suppression is applied. M0 and 12 measurements for labeling and control are acquired. | 8’ | Cerebral blood flow |
| Diffusion-prepared pCASL (DP- pCASL) sequence | TR = 4 sec, TE = 36.5 ms, FOV = 224 mm, matrix size = 64×64, 12 slices (10% oversampling), resolution = 3.5×3.5×8 mm3, label/control duration = 1500 ms, centric ordering, and optimized timing of background suppression for gray matter (GM) and white matter (WM) | 10’ | Water exchange rate across the blood-brain barrier |
| Total | | 44’ | |

Note: Additionally, a 3D multi-slab time-of-flight sequence is acquired to enable localization of the labelling plane and vessels, critical for the acquisition of pCASL and DP-CASL sequences.
