## Supplementary material for "Effects of a step-based physical activity program compared with usual care on functional capacity and heart-brain outcomes in individuals with heart failure with reduced ejection fraction: protocol for the STEP-IN multicenter randomized controlled trial": suppl. 9

### Supplemental Material 9. STEP-IN echocardiographic image acquisition protocol

This study imaging protocol standardizes the guidelines for the acquisition, optimization and recording of transthoracic echocardiographic examinations in the STEP IN trial. Its primary objective is to ensure maximum technical reproducibility and optimal image quality suitable for quantitative analysis.

#### 1. General specifications

##### 1.1. Equipment Specifications

- Ultrasound System: Vivid E95 echocardiography system (GE HealthCare).
- Transducer: Matrix array sector probe (1.5–4.6 MHz).

##### 1.2. Patient positioning and anthropometric measurements

- Left lateral decubitus for parasternal (long- and short-axis) and apical views. Supine position for subcostal and suprasternal notch views.
- Systematic recording of body mass, height, body mass index (BMI) and brachial blood pressure at the time of examination.

##### 1.4 Quality control standards

- Parallel alignment of the Doppler cursor with blood flow direction (angle of insonation <20º).
- Avoidance of foreshortening in apical views.
- Fine-tuning of gain settings and narrowing of sector width to optimize frame rate (recommended 60-90 fps) for myocardial strain and work analyses.
- Continuous ECG monitoring is mandatory throughout the acquisition process to ensure proper gating
  - Sinus Rhythm (SR): recording of a minimum of 3 consecutive cardiac cycles per view.
  - Atrial Fibrillation (AF) / Other arrhythmias: recording of a minimum of 5 to 10 continuous cardiac cycles

##### 1.3. Recording and storage protocol

- Acquisition of freeze images and digital cine-loops stored in native DICOM format.

### 2. View acquisition protocol

#### 2.1. Parasternal long-axis view (PLAX):

- Left-sided chambers: quantification of left ventricular end-diastolic diameter (LVEDD), Left ventricular end-systolic diameter (LVESD), left atrial anteroposterior dimension (LA), aortic root (AoIS), and ascending aorta (AoAT).
- Left ventricular outflow tract (LVOT): measured during mid-systole at the level of leaflet insertion points.
- Aortic valve: high-resolution dedicated 2D zoom with and without color Doppler
- Mitral valve: high-resolution dedicated 2D zoom with and without color Doppler
- Right ventricular inflow tract (RVIT) with and without color Doppler
- Right ventricular outflow tract (RVOT) with and without color Doppler

#### 2.2. Paraesternal short-axis view (PSAX)

- Transverse short-axis planes: serial cross-sectional recordings at the mitral valve, papillary muscle, and basal/great vessel levels.
- Great vessels: morphological and flow assessment of the pulmonary valve (PV) and aortic valve (AV).
- Continuous-wave (CW) Doppler recording for peak tricuspid regurgitation (TR) velocity estimation when proper alignment is achieved.
- Right ventricular outflow tract (RVOT) with and without color Doppler

#### 2.3. Apical window (2, 3, 4 and 5-chamber views)

##### 2.3.1. Right and left atria (4-chamber and 2-chamber)

- Left atrial volume: biplane left atrial volume quantification in apical 4- and 2-chamber views.
- Right atrial area: area quantification in apical 4-chambers views
- Left atrial strain (LAS)

##### 2.3.2. Left ventricle

- Left ventricular systolic function: left ventricular ejection fraction (LVEF) calculated using the modified Simpson's biplane method (4C and 2C) and 3D method
- Advanced echocardiography and myocardial deformation
  - Left ventricular global longitudinal strain (GLS).
  - Myocardial work analysis: global work index (GWI), global constructive work (GCW), global wasted work (GWW), and global work efficiency (GWE).

##### 2.3.3. Right ventricle

- Tricuspid annular plane systolic excursion (TAPSE) via M-mode.

- Tissue doppler imaging (TDI) of the lateral tricuspid annulus (S’ wave velocity)
- Right ventricular longitudinal strain (RV GLS)

##### 2.3.4. Mitral valve zoom (with/without color)

- Transmitral pulsed-wave (PW) Doppler: Measurement of peak early (E) and late (A) diastolic velocities, and E-wave deceleration time (DT).
- Tissue Doppler imaging (TDI) of the lateral and septal mitral annulus: E' waves
- PISA measurements (EROA, regurgitant volume) and vena contracta (VC): performed if mitral regurgitation (MR) is greater than mild.
- Continuous-wave (CW) Doppler across the mitral valve.

##### 2.3.5. Aortic valve zoom (with/without Color)

- Left ventricular outflow tract (LVOT) pulsed-wave (PW) Doppler
- Continuous-wave (CW) Doppler across the aortic valve
- Cardiac output (CO) / cardiac index (CI): velocity-time Integral (VTI) measurement at the left ventricular outflow tract (LVOT)
- PISA measurements (EROA, regurgitant volume) and vena contracta (VC): Performed if aortic regurgitation (AR) is greater than mild.

##### 2.3.6. Tricuspid valve zoom (With/Without Color)

- Continuous-wave (CW) Doppler**:** peak tricuspid regurgitation (TR) velocity.
- Estimation of systolic pulmonary artery pressure (sPAP): estimated via the TR peak velocity gradient added to estimated right atrial pressure.
- PISA measurements (EROA, regurgitant volume) and vena contracta (VC): performed if tricuspid regurgitation (TR) is greater than mild.

#### 2.4 Subcostal view

- Two-dimensional (2D) and M-mode diameter measurement.
- Evaluation of baseline diameter and respiratory variation during quiet breathing and forced sniff (inspiratory collapse).

#### 2.5 Supraesternal view

- Pulsed-wave Doppler recording in the descending aorta

### 3. References


1. Guidelines for the Standardization of Adult Echocardiography Reporting: Recommendations From the American Society of Echocardiography. J Am Soc Echocardiogr. 2025;38(9):735–774. DOI: 10.1016/j.echo.2025.06.001.

2. Nagueh SF, Sanborn DY, Oh JK, et al. Recommendations for the Evaluation of Left Ventricular Diastolic Function by Echocardiography and for Heart Failure With Preserved Ejection Fraction Diagnosis: An Update From the American Society of Echocardiography. J Am Soc Echocardiogr. 2025;38(7):537–569.
3. Praz F, Borger MA, Lanz J, et al. 2025 ESC/EACTS Guidelines for the Management of Valvular Heart Disease. EHJ.2025;46(44):4635–4736DOI: 10.1093/eurheartj/ehaf194.
4. Clinical Applications of Strain Echocardiography: A Clinical Consensus Statement From the American Society of Echocardiography Developed in Collaboration With the European Association of Cardiovascular Imaging of the European Society of Cardiology. European Heart Journal – Cardiovascular Imaging. 2026;27(3):335–368.
5. Lang RM, Badano LP, Mor-Avi V, et al. Recommendations for cardiac chamber quantification by echocardiography in adults: an update from the American Society of Echocardiography and the European Association of Cardiovascular Imaging. *J Am Soc Echocardiogr*. 2015;28(1):1-39.e14. doi:10.1016/j.echo.2014.10.003.
6. Voigt JU, Pedrizzetti G, Lysyansky P, et al. Definitions for a common standard for 2D speckle tracking echocardiography: consensus document of the EACVI/ASE/Industry Task Force to standardize deformation imaging. Eur Heart J Cardiovasc Imaging. 2015;16(1):1-11. doi:10.1093/ehjci/jeu184.
7. Mitchell C, Rahko PS, Blauwet LA, et al. Guidelines for performing a comprehensive transthoracic echocardiographic examination in adults: recommendations from the American Society of Echocardiography. J Am Soc Echocardiogr. 2019;32(1):1-64. doi:10.1016/j.echo.2018.06.004.
8. Rudski LG, Lai WW, Afilalo J, et al. Guidelines for the echocardiographic assessment of the right heart in adults: a report from the American Society of Echocardiography. J Am Soc Echocardiogr. 2010;23(7):685-713. doi:10.1016/j.echo.2010.05.010.
9. Zoghbi WA, Adams D, Bonow RO, et al. Recommendations for noninvasive evaluation of native valvular regurgitation: a report from the American Society of Echocardiography Developed in Collaboration with the Society for Cardiovascular Magnetic Resonance. J Am Soc Echocardiogr. 2017;30(4):303-371. doi:10.1016/j.echo.2017.01.007.
